# Clinical evaluation of risk-equivalent age with incomplete biomarker profiles

**DOI:** 10.64898/2026.11.26.26369069

**Authors:** Sheng Fong, Yi Ern Chew, Djakim D. Latumalea, Anastasiia A. Nefedova, Ruslan Gumerov, Lydia Cheong, Li Chang Ang, Tricia Chew, Joo Guan Yeo, Dennis Chuen Chai Seow, Xiaoting Huang, Jan Gruber

## Abstract

We evaluated LinAge3, a risk-equivalent clinical aging clock, in Singapore’s prospective CogAge cohort (71 geriatric outpatients, median follow-up 27 months). Higher LinAge3 relative to chronological age was associated with emergency department (ED) visits and the composite of death or ED-related admission (age- and sex-adjusted hazard ratio per seven-year increase in this gap for the composite, 1.79, 95% confidence interval 1.17-2.72). LinAge3 incorporates a comorbidity index that itself predicted both outcomes. Withholding the observed index and reconstructing it using probabilistic principal component analysis (PPCA) reduced the mean age gap by 3.2 years, nearly half its original value. The recalculated gap remained associated with both outcomes. Because incomplete biomarker profiles are common in clinical practice, we also withheld up to 20 less readily available laboratory inputs from the complete profiles of 4,071 adults in the 2001-2002 National Health and Nutrition Examination Survey (NHANES) wave. When all 20 were withheld, PPCA generally yielded age estimates closer to full-input values than training-mean imputation. LinAge3 yielded estimates for all 16,889 NHANES III adults aged 18-84 using a median of 48 of 58 inputs. In both sexes, LinAge3 discriminated 18-year mortality better than chronological age, with mean predictions within 1.24 percentage points of observed mortality.

## Main

Individuals of the same chronological age differ substantially in their health status, disease and mortality risk. Risk-equivalent aging clocks express this variation on an age scale, mapping an individual’s estimated risk to the age associated with equivalent risk in a defined reference population. For mortality-based clocks, this gives biological age an explicit prognostic interpretation^1–3^. Clinical application of these tools requires establishing whether such estimates identify people at risk of subsequent adverse outcomes. However, the comprehensive biomarker profiles available in research cohorts are often unavailable in routine clinical care. It is therefore equally important to establish whether risk-equivalent age estimates remain reliable and prognostically informative when individual measurements are missing.

The LinAge family of clocks applies this framework to clinical and laboratory measurements^4^. LinAge2 combined principal component analysis with survival modeling and improved mortality prediction beyond chronological age alone in the independent 2001-2002 wave of the National Health and Nutrition Examination Survey (NHANES). The principal components also link individual risk-equivalent age estimates to biomarker patterns associated with physiological decline, disease and mortality^5^.

Incomplete biomarker profiles present a common barrier to clinical application of compound metrics such as aging clocks. Measurement panels differ between clinics and studies, and individual measurements may be missing due to technical problems or participant-specific constraints even within standardized assessments. A rigid requirement for complete biomarker profiles can therefore restrict application and exclude participants with otherwise informative data^6^. Aging clock studies have used various forms of imputation to accommodate unavailable measurements^7–9^. However, imputed values may differ from unobserved measurements, potentially altering the inferred physiological profile and resulting risk-equivalent age. Such deviations may also affect the clock’s ability to predict subsequent outcomes. Evaluating approaches to handling missing predictors therefore requires assessing both the stability of individual age estimates and the preservation of prognostic information^10^.

LinAge3 extends the LinAge framework across a broader adult age range and uses probabilistic principal component analysis (PPCA) to accommodate incomplete profiles. PPCA provides a natural extension of the clock’s principal component structure, allowing component scores to be estimated from available measurements without first explicitly imputing individual missing parameter values^11^. PPCA uses the sex-specific covariance structure estimated in the development cohort to infer the expected component scores conditional on the available measurements. A simple alternative to this approach is training-mean imputation, which replaces unavailable measurements with their development-cohort means^12^. Neither approach requires fitting an imputation model in the target population.

Using the same fixed LinAge3 model across three cohorts, we examined its prognostic value in geriatric care and its robustness to missing measurements. In CogAge, an ongoing prospective cohort of geriatric outpatients in Singapore, we investigated whether the baseline difference between risk-equivalent and chronological age (ΔLinAge3) predicted subsequent adverse clinical events, including mortality, emergency department (ED) visits and resulting hospital admissions. We compared these associations with those of clinician-assessed frailty and a comorbidity index.

To further evaluate these approaches to handling missing data, we withheld selected inputs in the NHANES 2001-2002 validation wave and compared how well PPCA and training-mean imputation preserved individual age estimates. We also examined how these omissions affected mortality prediction using PPCA. We then applied the fixed LinAge3 model to the available baseline measurements in NHANES III (1988-1994). We quantified the proportion of participants for whom the model yielded an estimate and assessed mortality discrimination, prediction error and agreement between predicted and observed mortality. We also examined whether a lower risk-equivalent age relative to chronological age at baseline was associated with survival to age 100 in NHANES III.

## Results

### Stability of risk-equivalent age estimates with incomplete biomarker profiles

To evaluate the clinical applicability of risk-equivalent age, we examined performance with incomplete biomarker profiles in NHANES before assessing subsequent adverse outcomes in CogAge. LinAge3 was developed in 3,691 adults aged 18-84 years from NHANES 1999-2000. Of the 4,193 adults in the same age range eligible for mortality analysis in NHANES 2001-2002, 4,071 had complete baseline profiles comprising all 58 LinAge3 inputs. All omission experiments in NHANES 2001-2002 were conducted in this group.

We selected 20 inputs identified through feedback from clinical and academic collaborators as expensive, commonly unavailable or difficult to obtain in clinical settings or research datasets. These included all urinary measurements, N-terminal pro-B-type natriuretic peptide (NT-proBNP), lactate dehydrogenase (LDH) and selected additional laboratory measurements. We organized these parameters into nine biomarker groups based on common missingness patterns (Supplementary Fig. 1a-i). We then evaluated omission of each individual group and selected combinations, including simultaneous omission of all 20 inputs as the most extensive test. We compared PPCA with training-mean imputation, a readily implementable approach for clinical use that replaces unavailable measurements with their development-cohort means. Both approaches were evaluated within the same fixed LinAge3 model.

We quantified changes using mean absolute error (MAE), defined as the average absolute difference between estimates obtained with incomplete and full biomarker profiles. After omission of all 20 inputs, MAE with PPCA ranged from 2.40 to 3.25 years in men and 1.98 to 2.22 years in women across age groups (Fig. 1a).

**Fig. 1:**
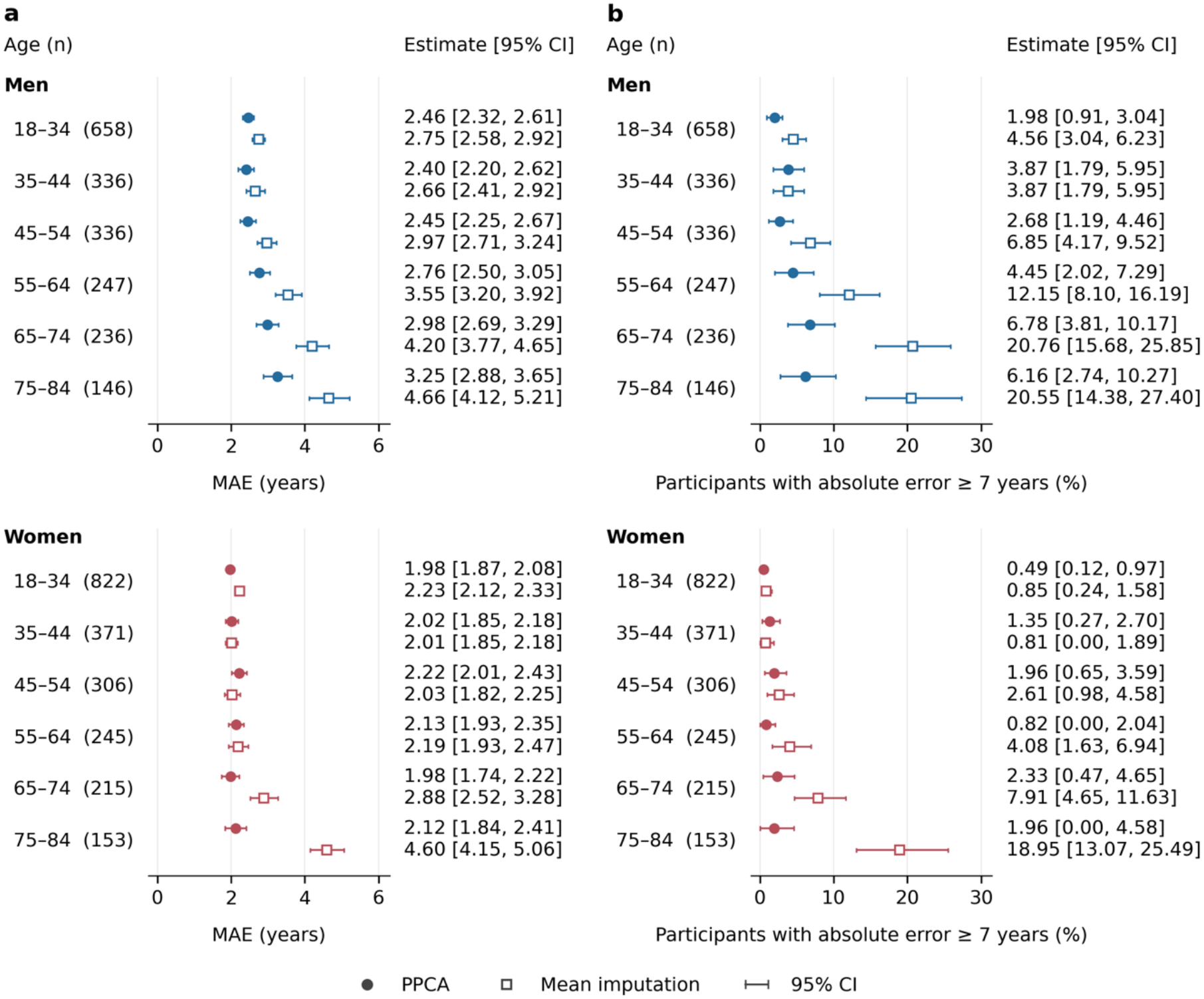
Robustness of LinAge3 estimates to missing biomarker measurements in NHANES 2001-2002. In 4,071 participants with complete baseline profiles, LinAge3 was recalculated after simultaneous omission of 20 selected inputs (Supplementary Fig. 1a-i) using probabilistic principal component analysis (PPCA) or training-mean imputation. **a,** Mean absolute error (MAE) relative to each participant’s full-input estimate. **b,** Percentage of participants with an absolute error ≥ 7 years. Pointwise 95% confidence intervals (CIs) were obtained from 10,000 paired participant bootstrap resamples within each sex and age group using the percentile method.

Training-mean imputation generally produced larger deviations from full-input LinAge3 estimates than PPCA, with the largest differences occurring at ages 75-84 years. Among men in this age group, MAE fell from 4.66 years with training-mean imputation to 3.25 years with PPCA (paired difference −1.41 years, 95% confidence interval (CI) −1.80 to −0.99). In women, MAE fell from 4.60 to 2.12 years (paired difference −2.48 years, 95% CI −2.97 to −1.99). After Holm adjustment, MAE was significantly lower with PPCA in all male age groups and in women aged 18-34 and 65-84 years (Fig. 1a and Supplementary Table 1).

To contextualize the magnitude of these deviations, we related them to Singapore’s mortality rate doubling time (MRDT), the age interval over which population mortality rates double. A log-linear fit to 2025 resident age-specific death rates across ages 40-89 years yielded an MRDT of 6.77 years, rounded to seven years (Methods). Training-mean imputation produced MAEs exceeding half the rounded MRDT (3.5 years) in men aged 55-84 years and women aged 75-84 years, whereas MAE with PPCA remained below 3.5 years in every sex and age group. On this rounded reference scale, an upward shift of half an MRDT corresponds to approximately 41% higher mortality rates, illustrating the potential significance of these age deviations.

To assess larger shifts, we quantified the proportion of participants whose age estimates differed from their full-input values by at least seven years. At ages 75-84 years, such deviations occurred in approximately one in five participants with training-mean imputation (20.55% of men and 18.95% of women), compared with 6.16% of men and 1.96% of women with PPCA (Fig. 1b). After Holm adjustment, these deviations were significantly less frequent with PPCA in men aged 18-34 and 45-84 years and in women aged 65-84 years (Supplementary Table 2).

For each selected biomarker group tested individually, omission resulted in relatively small deviations from full-input LinAge3 estimates, with MAE below two years across all sex and age groups (Supplementary Fig. 1a-i). Simultaneous omission of six selected inputs – urine albumin, urine creatinine, urine albumin-to-creatinine ratio, NT-proBNP, LDH and uric acid – also produced relatively small deviations, with MAE ranging from 1.49 to 1.68 years in men and 1.85 to 2.18 years in women (Supplementary Fig. 1j).

We additionally examined the effect of withholding the comorbidity and self-health indices. Omission of either index alone produced MAE below two years in every sex and age group (Supplementary Fig. 1k,l). Joint omission yielded MAE of 0.89-2.18 years in men and 0.99-2.26 years in women (Supplementary Fig. 1m). When both indices were omitted together with the six laboratory inputs, MAE ranged from 1.84 to 3.05 years in men and 2.09 to 3.41 years in women (Supplementary Fig. 1n).

### Mortality prediction with incomplete biomarker profiles

We next examined whether LinAge3 retained its ability to predict mortality when missing measurements were handled using PPCA. Among the 4,071 participants with complete baseline profiles, 792 deaths were recorded. Three complementary metrics assessed different aspects of prediction. Uno’s concordance index (C-index) measured whether participants assigned higher risk tended to die sooner. The time-dependent area under the receiver operating characteristic curve (AUROC) assessed how well LinAge3 distinguished participants who died within 18 years from those who survived beyond that horizon. The Brier score measured overall error in predicted 18-year mortality probabilities. Higher C-index and AUROC values and lower Brier scores indicate better performance. Each measure was benchmarked against chronological age. Estimates obtained after omission of six or 20 laboratory inputs were additionally compared with full-input LinAge3.

With full inputs, LinAge3 predicted mortality better than chronological age across all three metrics in both sexes. C-indices were 0.8572 versus 0.8291 in men and 0.8908 versus 0.8732 in women (Holm-adjusted *P* = 9.10E-10 and 7.41E-06, respectively). Improvements in AUROC and Brier score were also significant after Holm adjustment. The comorbidity index alone performed worse than chronological age across all three metrics in both sexes (all Holm-adjusted *P* < 0.05; Fig. 2a-f and Supplementary Table 3).

**Fig. 2:**
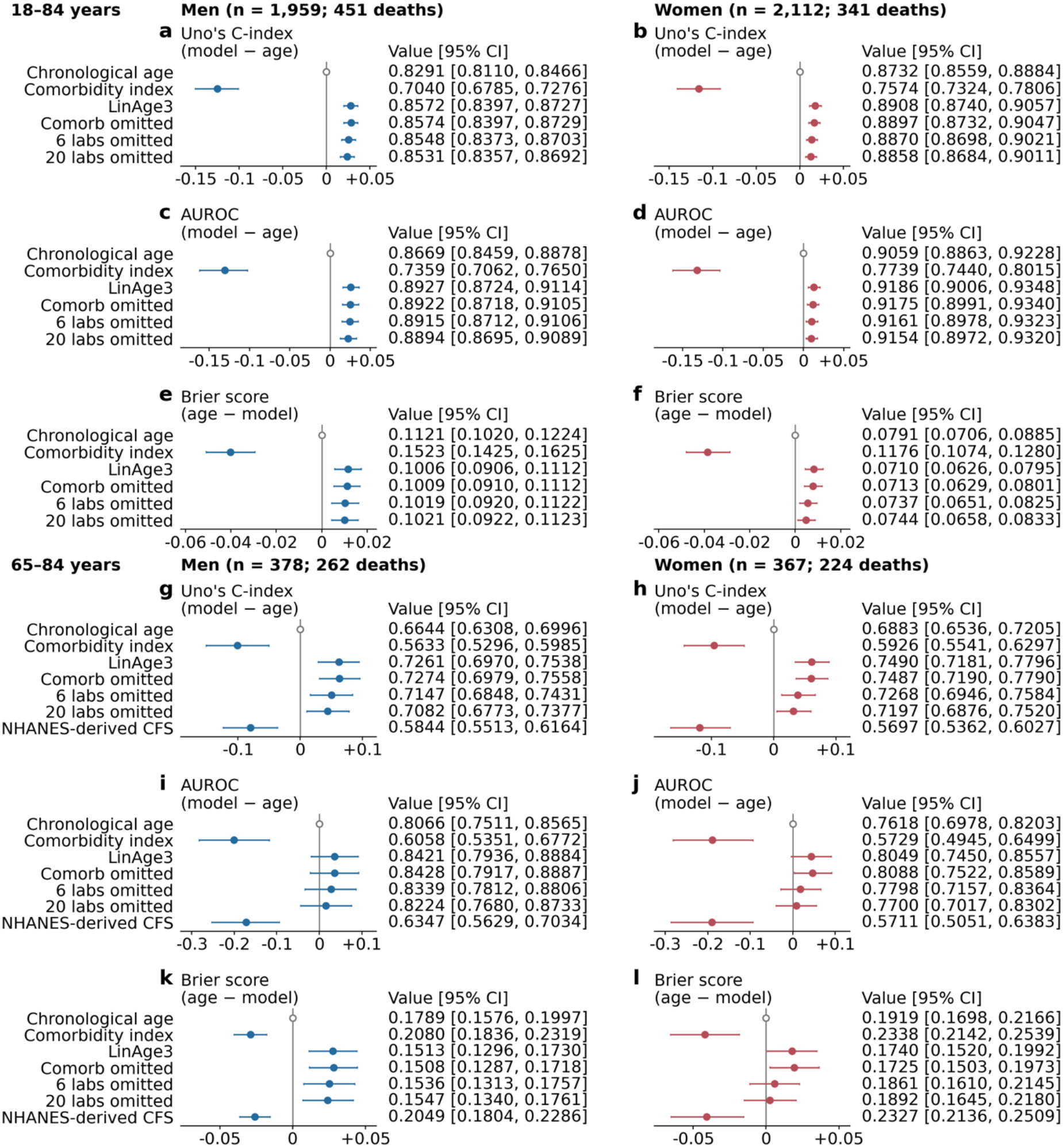
Mortality prediction by LinAge3 and comparator measures in NHANES 2001-2002. Performance was evaluated over 18 years among participants aged 18-84 years (**a-f**) and a common analysis subset aged 65-84 years with NHANES-derived Clinical Frailty Scale (CFS) scores (**g-l**). Points show paired differences from chronological age, with positive values indicating better performance across all metrics. Bars show pointwise 95% percentile confidence intervals (CIs) from 2,000 paired participant bootstrap resamples within each sex and analysis cohort. Numerical columns show absolute performance estimates with 95% CIs. All omission conditions used the same fixed LinAge3 model with probabilistic principal component analysis. “Comorb omitted” denotes omission of the observed comorbidity index. “6 labs omitted” and “20 labs omitted” denote omission of the laboratory inputs shown in Supplementary Fig. 1j and Supplementary Fig. 1a-i, respectively. AUROC, time-dependent area under the receiver operating characteristic curve. C-index, concordance index.

After omission of six or 20 laboratory inputs, LinAge3 retained higher C-indices and AUROCs and lower Brier scores than chronological age alone in both sexes aged 18-84 years. After Holm adjustment, all three differences remained significant in men, whereas only the C-index difference remained significant in women (Fig. 2a-f and Supplementary Table 3).

Relative to full-input LinAge3, omission of six and 20 laboratory inputs significantly reduced the C-index in women by 0.0038 (95% CI 0.0017 to 0.0061) and 0.0050 (95% CI 0.0025 to 0.0077), respectively. The Brier score also increased significantly in women, by 0.0027 (95% CI 0.0009 to 0.0045) and 0.0034 (95% CI 0.0015 to 0.0054), respectively. Neither omission significantly altered AUROC in women or any of the three metrics in men after Holm adjustment (Supplementary Table 4).

To assess performance in older adults and enable comparison with NHANES-derived Clinical Frailty Scale (CFS), we repeated the analyses in a common subset of 745 participants aged 65-84 years. With full inputs, LinAge3 achieved higher C-indices than chronological age in men (0.7261 versus 0.6644; Holm-adjusted *P* = 0.0038) and women (0.7490 versus 0.6883; adjusted *P* = 3.57E-04). Brier scores were significantly lower only in men, whereas AUROC differences were not significant in either sex after Holm adjustment. Both the comorbidity index and NHANES-derived CFS performed worse than chronological age across all three metrics in both sexes (all Holm-adjusted *P* < 0.05; Fig. 2g-l and Supplementary Table 3).

In this subset of older subjects, omission of six laboratory inputs left the C-index significantly higher and the Brier score significantly lower than those for chronological age alone only in men (both Holm-adjusted *P* = 0.0275). After omission of 20 laboratory inputs, only the lower Brier score in men remained significant (adjusted *P* = 0.0407). AUROC differences were not significant in either sex under either omission condition (Fig. 2g-l and Supplementary Table 3).

Compared with full-input LinAge3, omission of six or 20 inputs significantly reduced the C-index in older women by 0.0222 and 0.0293, respectively. Both omission conditions also significantly reduced AUROC and increased the Brier score. In men, none of the changes relative to full-input LinAge3 reached significance after Holm adjustment (Supplementary Table 4).

To simulate its unavailability in practice, we withheld the comorbidity index and reconstructed it using the same fixed PPCA model used for unavailable laboratory inputs. Mortality prediction remained close to that obtained with the observed index. At ages 18-84 years, LinAge3 outperformed chronological age alone on all three metrics in both sexes after Holm adjustment. At ages 65-84 years, the only significant advantages over chronological age alone were higher C-indices in both sexes and a lower Brier score in men (Fig. 2 and Supplementary Table 3).

Finally, we assessed how omitting inputs affected calibration of 18-year mortality predictions in all 4,071 participants. With full inputs, mean predicted mortality was 25.5% in men (versus 23.2% observed) and 16.4% in women (versus 16.4% observed). Omitting the comorbidity index, six laboratory inputs or 20 laboratory inputs changed mean predicted mortality across all ages by at most 1.1 percentage points in either sex relative to full inputs. Across all four input conditions, point estimates indicated overprediction at ages 65-74 years and underprediction at ages 75-84 years in both sexes. With full inputs, overprediction was 12.0 percentage points and underprediction was 7.1 points in men, with smaller gaps in women. The largest absolute calibration gaps occurred at ages 65-74 years after omission of six laboratory inputs, when overprediction reached 12.5 percentage points in men and 6.0 points in women. All 28 pointwise 95% CIs for calibration gaps in women included zero (Supplementary Table 5).

### Survival stratification within age groups

We next asked whether the difference between full-input LinAge3 and chronological age (ΔLinAge3) distinguished long-term survival among participants of similar age in NHANES 2001-2002. We compared survival between participants in the highest (biologically older) and lowest (biologically younger) quartiles of ΔLinAge3, defined separately for men and women within each of six age groups spanning 18-84 years. Corresponding comparisons were made for the comorbidity index and, at ages 65-84 years, NHANES-derived CFS.

After Holm adjustment, survival was significantly lower in the high ΔLinAge3 group than in the low group in every age group from 35 to 84 years in men and from 45 to 84 years in women (adjusted log-rank *P* < 0.05 in all these groups and *P* > 0.05 at younger ages, Fig. 3 and Supplementary Table 6).

**Fig. 3:**
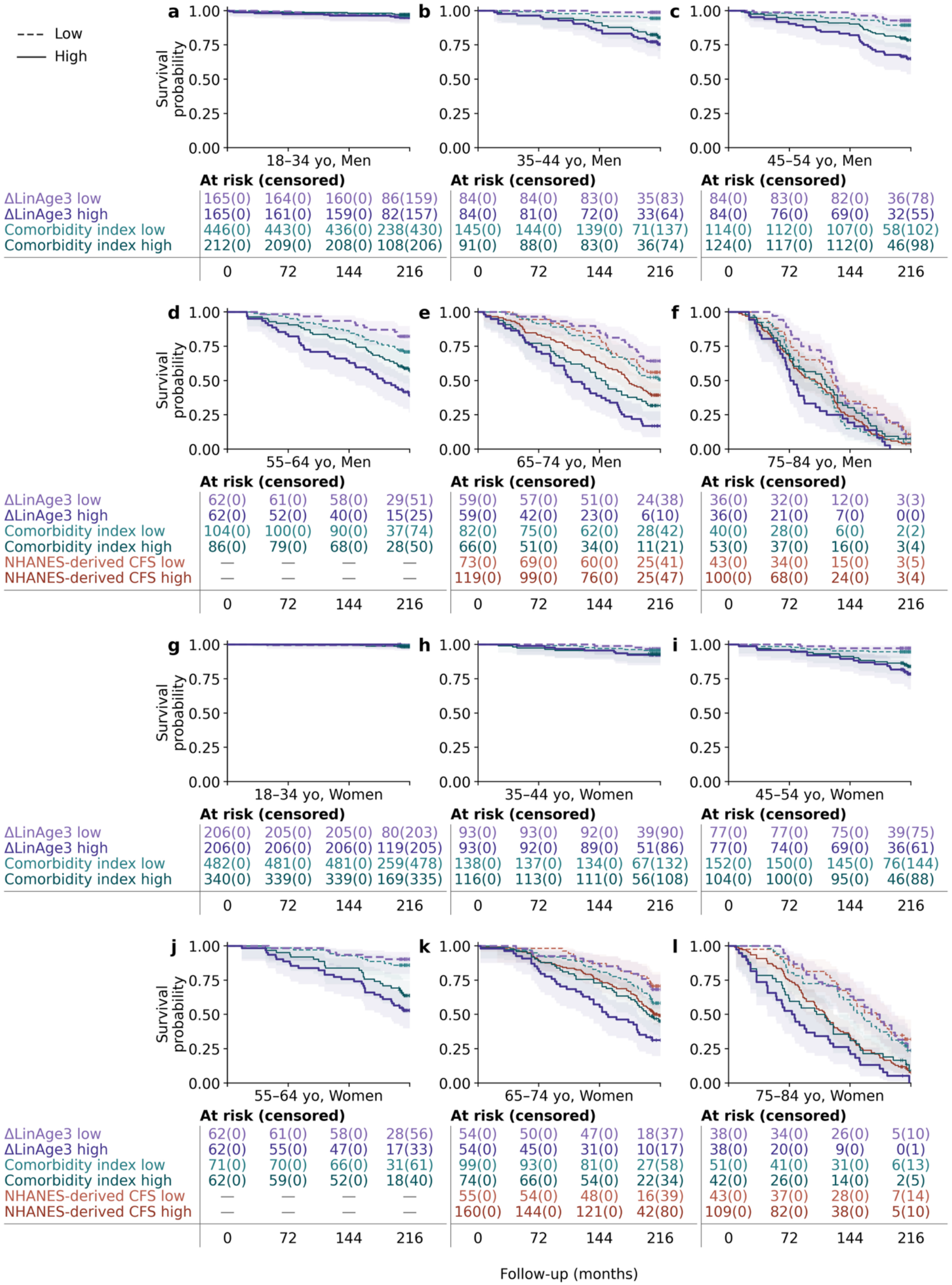
Survival stratification by ΔLinAge3 and comparator measures in NHANES 2001-2002. Kaplan-Meier curves show 18-year survival in men (**a-f**) and women (**g-l**). Low and high groups comprise scores at or below the 25th percentile and at or above the 75th percentile within each sex, age group and analysis cohort, including ties. Grouping was based on 4,066 participants, with a common subset of 745 aged 65-84 years used for all measures in panels **e,f,k,l**. Shaded bands show pointwise 95% confidence intervals and plus signs indicate censoring. Risk tables show numbers at risk immediately before each time point and cumulative numbers censored through that time in parentheses, including administrative censoring at 216 months. Dashes indicate that NHANES-derived Clinical Frailty Scale (CFS) scores were not evaluated. yo, years old.

At ages 55-64 years, estimated 18-year survival in the high versus low ΔLinAge3 groups was 39.1% versus 82.3% in men and 53.0% versus 90.3% in women. At ages 65-74 years, the corresponding estimates were 16.9% versus 64.4% in men and 31.4% versus 68.4% in women (Fig. 3d,e,j,k and Supplementary Table 7).

For the comorbidity index, survival differences between high- and low-score groups remained significant after Holm adjustment only in men aged 35-44 and 65-74 years and in women aged 55-64 years. For NHANES-derived CFS, the corresponding difference remained significant only in women aged 75-84 years (Fig. 3 and Supplementary Table 6).

### External validation of LinAge3 with incomplete biomarker profiles in NHANES III

NHANES III (1988-1994) and the 1999-2002 cycles of continuous NHANES recruited independent population-based samples roughly a decade apart, with different examination teams and laboratory methods^4^. Having examined the effects of withholding selected measurements from complete profiles in NHANES 2001-2002, we next asked whether the same model could estimate risk-equivalent age and predict mortality using the measurements available at baseline in NHANES III. NT-proBNP was unavailable throughout NHANES III, and the survey captured only 17 of the 22 items in the original comorbidity index. With this reduced index and a median of 48 of 58 inputs available per participant, the fixed model yielded a LinAge3 estimate for all 16,889 participants aged 18-84 years.

After exclusion of 39 participants ineligible for mortality linkage and 194 who died from accidental causes, 16,656 participants remained in the mortality analysis, of whom 4,288 died within 18 years. LinAge3 discriminated mortality risk better than chronological age alone, with C-indices of 0.8669 versus 0.8421 in men and 0.8745 versus 0.8567 in women. AUROCs were also higher and Brier scores lower in both sexes. All six paired comparisons favored LinAge3 (*P* = 5.0E-04 for each comparison, Fig. 4a,b). Mean predicted 18-year mortality was 29.8% in men and 21.2% in women, compared with observed mortality of 29.5% and 22.5%, respectively (Fig. 4a,b).

**Fig. 4:**
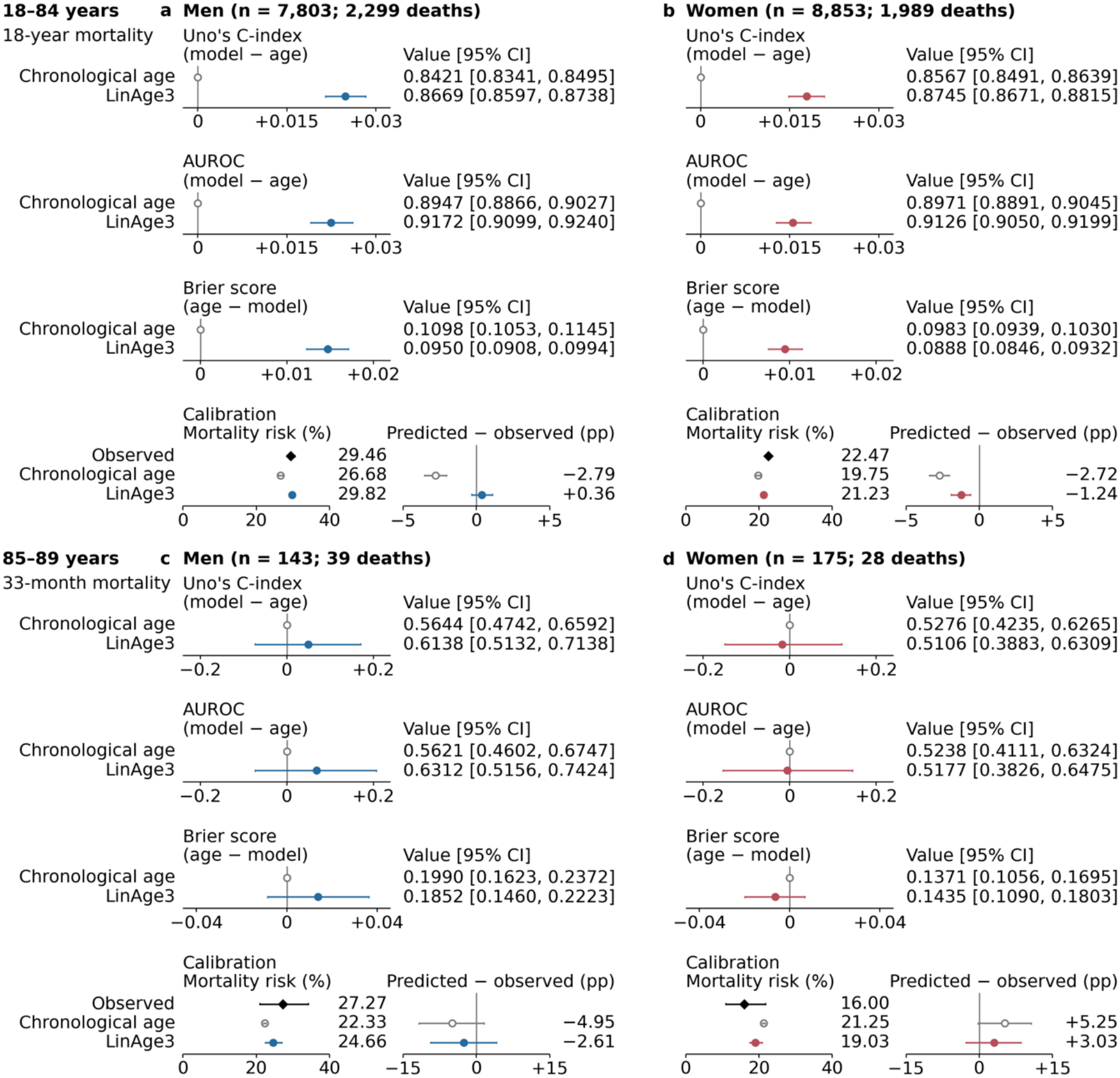
External validation of LinAge3 mortality predictions in NHANES III. The fixed LinAge3 model was applied to available baseline measurements, including a 17-item comorbidity index. Mortality prediction was evaluated over 18 years in men (**a**) and women (**b**) aged 18-84 years and, in an exploratory analysis, over 33 months in men (**c**) and women (**d**) aged 85-89 years. For Uno’s concordance index (C-index), time-dependent area under the receiver operating characteristic curve (AUROC) and Brier score, points show paired differences from chronological age alone. Positive differences favor LinAge3 for all three metrics. Numerical columns show the absolute estimates. The left calibration plot shows mean predicted and observed mortality (%). The right plot shows predicted minus observed mortality in percentage points (pp), with positive values indicating overprediction. Bars show 95% percentile confidence intervals (CIs) from 2,000 paired bootstrap resamples of participants within each sex and age group.

Because CogAge included patients older than 84 years, the upper age limit for model development, we explored mortality prediction in NHANES III participants aged 85-89 years. We used a 33-month horizon to approximate the longest follow-up in CogAge. In both sexes, mean predicted mortality was closer to observed mortality with LinAge3 than with chronological age alone. The 95% CIs for all paired differences between models in C-index, AUROC and Brier score included zero (Fig. 4c,d).

To assess mortality prediction among participants with the most complete profiles, we compared the full NHANES III mortality cohort (*n* = 16,656) aged 18-84 years with the subset of 2,009 participants for whom only NT-proBNP was unavailable. Both analyses used the same fixed LinAge3 model and 17-item comorbidity index. C-indices, AUROCs and Brier scores for 18-year mortality were similar in the full cohort and the subset, with no significant differences in either sex after Holm adjustment (all adjusted *P* ≥ 0.342). The gap between mean predicted and observed mortality also did not differ significantly between the two analyses (adjusted *P* = 0.170 in men and 0.983 in women, Supplementary Fig. 2).

Because NHANES III captured only 17 of the 22 comorbidity items used in continuous NHANES, we examined how much mortality prediction depended on the observed 17-item index in the 15,812 participants for whom it could be calculated from questionnaire responses. Across both sexes, replacing the observed index with its bounded PPCA estimate reduced the C-index and AUROC by at most 0.00144 and 0.00117, respectively, and increased the Brier score by at most 0.00199. Mean predicted 18-year mortality fell by 1.60 percentage points in men (95% CI 1.48 to 1.71) and 1.41 points in women (1.30 to 1.52), shifting slight overprediction to slight underprediction in men and modestly increasing underprediction in women (Supplementary Fig. 3).

### Baseline ΔLinAge3 and survival to age 100 in NHANES III

To examine longer-term prognosis in older adults, we asked whether NHANES III participants who survived to age 100 or beyond had a lower baseline ΔLinAge3 than peers of similar age at examination who died before 100. Of the 114 participants classified as having reached age 100, 106 met the eligibility criteria for matching. Among the matched pairs, mean baseline ΔLinAge3 was −0.33 years in future centenarians and +3.02 years in their matched peers (mean paired difference −3.36 years, 95% CI −5.05 to −1.66, *P* = 1.57E-04). The difference was largest among those aged 70-79 years at examination (−5.37 years, 95% CI −7.92 to −2.82). Among the 27 pairs aged 85-89 years at examination, the estimated difference was close to zero at −0.06 years, although the 95% CI was wide (−3.34 to 3.22 years) (Fig. 5a).

**Fig. 5:**
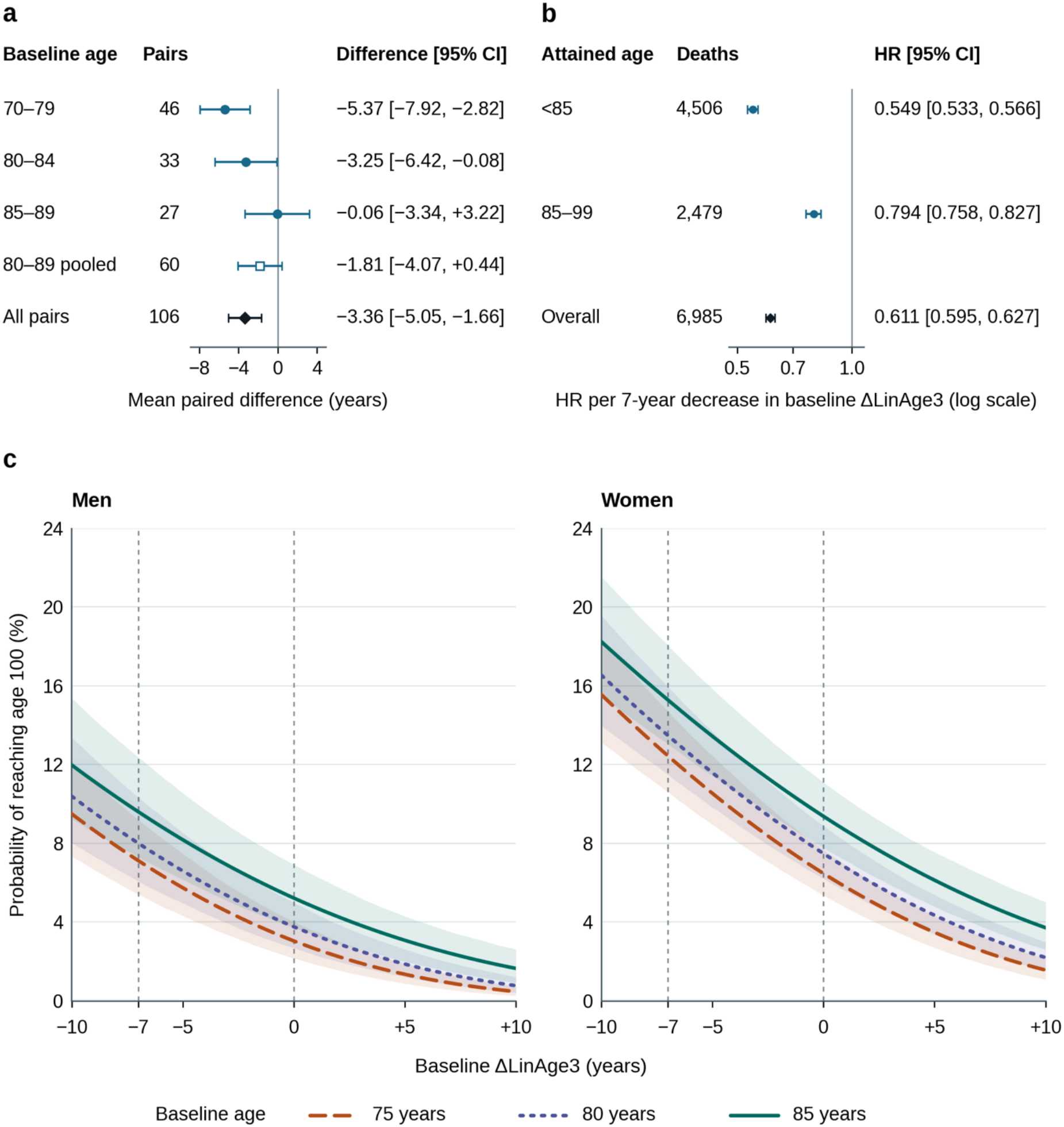
Baseline ΔLinAge3 and survival to age 100 in NHANES III. **a,** Each of 106 participants who reached age 100 was matched by age, sex and survey phase to one peer who died before the age of 100. Points show mean paired differences in baseline ΔLinAge3, with negative values indicating lower ΔLinAge3 in future centenarians. The open square shows the pooled estimate for baseline ages 80-84 and 85-89 years. Horizontal bars show 95% confidence intervals (CIs) for the mean paired differences. **b,** Points show hazard ratios (HRs) for death from any cause before age 100 per seven-year decrease in baseline ΔLinAge3. HRs were estimated overall and by attained age (age during follow-up) using sex-stratified Cox models in 17,179 participants aged 18-89 years at examination. Horizontal bars show 95% CIs from 1,000 bootstrap refits. **c,** Curves show the estimated probability of reaching age 100 across baseline ΔLinAge3 values for men (left) and women (right), conditional on survival to the indicated baseline age of 75, 80 or 85 years. Vertical dashed lines mark baseline ΔLinAge3 values of - 7 and 0 years. Shading shows pointwise 95% CIs from 2,000 bootstrap refits.

Across all 17,179 participants with linked mortality follow-up, the hazard of death before age 100 was 38.9% lower per seven-year decrease in baseline ΔLinAge3 (HR 0.611, 95% CI 0.595 to 0.627). The association was stronger before participants reached age 85 than at attained ages 85-99 years (HR 0.549 versus 0.794, *P* for interaction = 1.98E-46, Fig. 5b). At a baseline age of 75 years, the estimated probabilities of reaching age 100 with a ΔLinAge3 of −7 versus 0 years (a contrast of approximately one Singapore MRDT) were 7.12% versus 3.04% in men and 12.44% versus 6.47% in women (Fig. 5c).

For 49 of the 114 participants classified as centenarians, survival to age 100 was inferred from the absence of a recorded death. To assess the potential impact of misclassification, we repeated the analyses after excluding these participants. Baseline ΔLinAge3 remained significantly lower in centenarians than in their rematched peers (64 pairs, mean paired difference −2.49 years, 95% CI −4.61 to −0.37, *P* = 0.022, Supplementary Fig. 4a). The overall HR for mortality before age 100 was virtually unchanged (0.609 versus 0.611 in the primary analysis, Supplementary Fig. 4b), although the estimated probabilities of reaching age 100 were lower in both sexes at all three baseline ages examined (Supplementary Fig. 4c).

### Clinical application in the CogAge cohort

After evaluating long-term mortality prediction in the population-based NHANES cohorts, we examined whether LinAge3 retained its prognostic value in a clinical population outside the United States. CogAge is an ongoing prospective cohort of older adults attending geriatric outpatient clinics in Singapore. We applied the fixed model to baseline measurements and evaluated associations between ΔLinAge3 and subsequent adverse clinical outcomes. The 71 participants had a mean chronological age of 79.7 ± 6.8 years. Among participants, 69.0% were women and 94.4% were Chinese. Mean baseline ΔLinAge3 was 6.8 ± 7.1 years (Table 1).

**Table 1.** Baseline characteristics of CogAge participants (*n* = 71).

|  |  |
|---|---|
| Chronological age (years) | 79.7 ± 6.8 |
| Female sex | 49 (69.0%) |
| Ethnicity |  |
| Chinese | 67 (94.4%) |
| Malay | 3 (4.2%) |
| Indian | 1 (1.4%) |
| Level of education |  |
| No formal education | 13 (18.3%) |
| Primary school | 19 (26.8%) |
| Secondary school | 21 (29.6%) |
| Tertiary education | 12 (16.9%) |
| Degree and above | 6 (8.5%) |
| Current smoking |  |
| No | 69 (97.2%) |
| Yes | 2 (2.8%) |
| Alcohol consumption |  |
| No | 70 (98.6%) |
| Yes | 1 (1.4%) |
| Clinician-assessed Clinical Frailty Scale (CFS) |  |
| CFS 3 | 32 (45.1%) |
| CFS 5 | 34 (47.9%) |
| CFS 6 | 5 (7.0%) |
| Comorbidity index | 0.22 ± 0.11 |
| Risk-equivalent age |  |
| LinAge3 (years) | 86.5 ± 10.1 |
| ΔLinAge3 (years) | 6.8 ± 7.1 |

Data are presented as mean ± standard deviation or number (%).

Two participants (2.8%) had missing LinAge3 inputs. Urine albumin, urine creatinine and their ratio were unavailable for one participant who declined urine collection, and mean platelet volume was unavailable for another because of a laboratory reporting error.

Over a median follow-up of 27.0 months (interquartile range (IQR) 25.4-29.5), 21 participants died or experienced an ED-related hospital admission, 27 had an ED visit and 19 had an ED-related admission (Supplementary Table 8). Higher baseline ΔLinAge3 predicted all three outcomes after adjustment for chronological age and sex. Per seven-year increase in ΔLinAge3, approximately one MRDT in Singapore, hazard ratios (HRs) were 1.79 (95% CI 1.17 to 2.72) for death or ED-related admission, 1.80 (1.22 to 2.62) for ED visits and 1.80 (1.16 to 2.75) for ED-related admissions. The comorbidity index, one of the inputs to LinAge3, was also associated with all three outcomes, whereas associations with clinician-assessed CFS did not reach statistical significance (Fig. 6a).

**Fig. 6:**
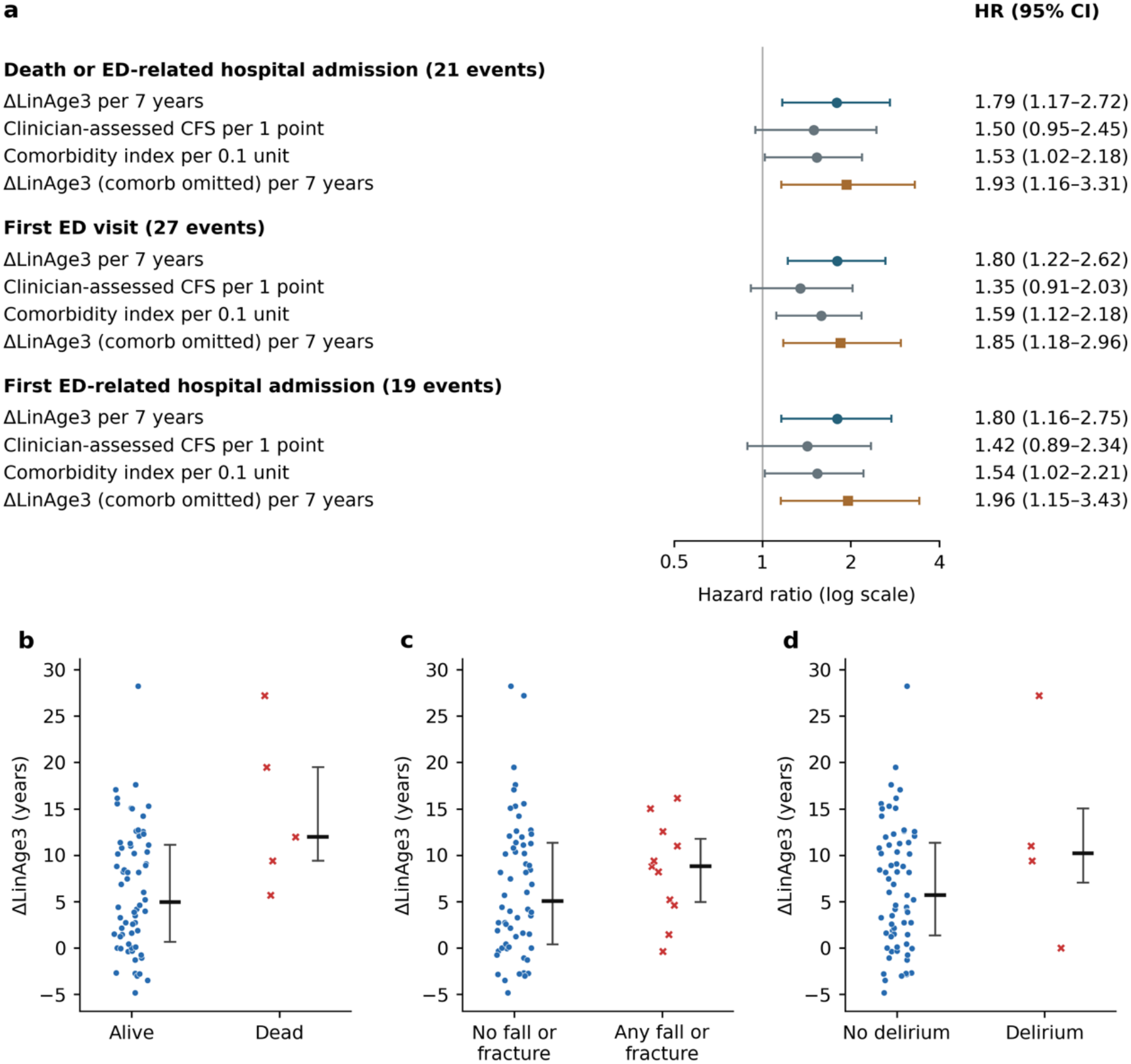
LinAge3 and subsequent adverse outcomes in CogAge. **a,** Associations of baseline ΔLinAge3, clinician-assessed Clinical Frailty Scale (CFS), comorbidity index and ΔLinAge3 (comorb omitted) with death or emergency department (ED)-related hospital admission, first ED visit and first ED-related hospital admission in 71 participants. Each measure was evaluated in a separate Firth-penalized Cox model adjusted for chronological age and sex. Nonfatal outcomes used cause-specific models with follow-up censored at death. Points show hazard ratios (HRs) and bars show pointwise 95% profile penalized-likelihood confidence intervals (CIs). “Comorb omitted” denotes omission of the observed comorbidity index, handled using the same fixed probabilistic principal component analysis procedure as unavailable laboratory inputs. **b-d,** Baseline ΔLinAge3 according to subsequent mortality (**b**; 66 alive and 5 deceased), any fall or fracture (**c**; 60 without and 11 with an event) and delirium (**d**; 67 without and 4 with delirium). Horizontal bars mark medians and capped vertical bars span the interquartile range. Group comparisons used exact two-sided Mann-Whitney U tests.

Withholding the observed comorbidity index and reconstructing it using PPCA lowered ΔLinAge3 by a mean of 3.2 years, although original and recalculated estimates remained strongly correlated (Pearson’s *r* = 0.937). Associations with all three outcomes also persisted, with HRs per seven-year increase of 1.93 (95% CI 1.16 to 3.31) for death or ED-related admission, 1.85 (1.18 to 2.96) for ED visits and 1.96 (1.15 to 3.43) for ED-related admissions (Fig. 6a).

Given the limited number of deaths during follow-up (*n* = 5), we performed an exploratory comparison of baseline ΔLinAge3 between participants who died and those who survived. Participants who subsequently died had significantly higher baseline ΔLinAge3 than survivors (median [IQR], 11.99 [9.37-19.49] versus 4.92 [0.65-11.10] years; *P* = 0.0306; Fig. 6b). Only 0.87% of 10,000 randomly sampled groups of five participants had a mean ΔLinAge3 at least as high as that of the five participants who died (14.75 years, Supplementary Fig. 5). Differences in baseline ΔLinAge3 according to subsequent fall or fracture status (*P* = 0.2877) or delirium status (*P* = 0.3770) did not reach statistical significance (Fig. 6c,d).

### Risk-equivalent age in a matched case example

In CogAge, we expressed associations with subsequent clinical outcomes per seven-year increase in ΔLinAge3. For an individual patient, the magnitude of the age gap can be placed in context by comparison with peers of similar age and the same sex (Fig. 7). To construct the example, we matched a CogAge participant who subsequently died to a participant from continuous NHANES. We matched first on sex and the closest available chronological age. We then matched on the direction and magnitude of the three largest principal component contributions, by absolute value, to the CogAge participant’s risk-equivalent age. The matched NHANES participant was a 70-year-old woman with a risk-equivalent age of 80.6 years. Her estimate was 10.6 years above her chronological age and exceeded that of approximately 92% of women of similar age in the reference group. The figure pairs her overall estimate with an illustrative organ-system profile informed by the CogAge participant’s recorded conditions.

**Fig. 7:**
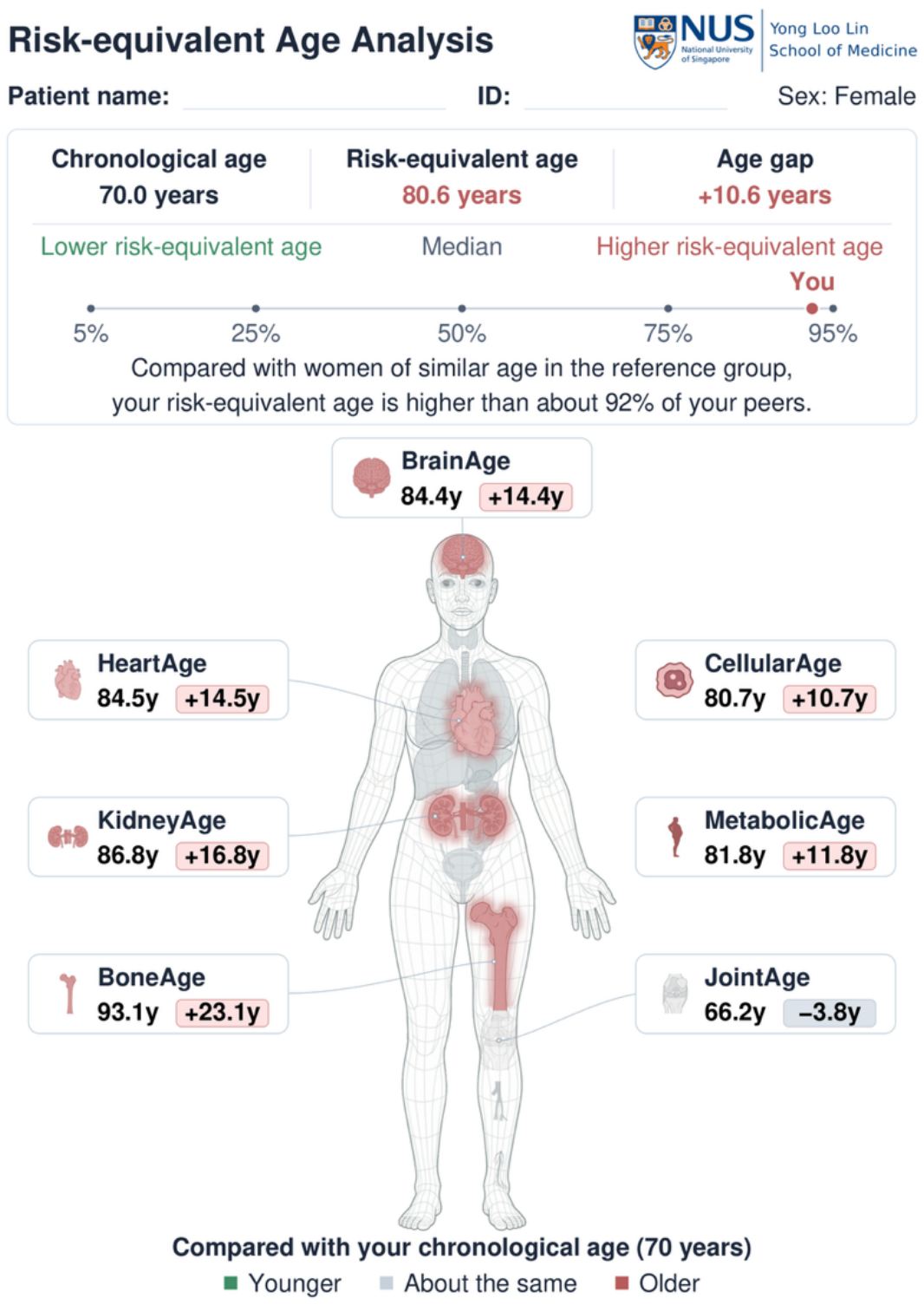
Illustrative risk-equivalent age report. The report shows chronological age, LinAge3 and ΔLinAge3 for a 70-year-old woman from continuous NHANES matched to a CogAge participant. The percentile indicates her position relative to women of similar chronological age in the NHANES 1999-2002 reference population. The CogAge participant’s recorded conditions guided the selection of clinical features shown in the body diagram. The domain-specific ages are illustrative and were not evaluated in this study.

## Discussion

Our findings provide evidence for the prognostic relevance of risk-equivalent age in geriatric care and its application with incomplete biomarker profiles. In CogAge, higher baseline ΔLinAge3 significantly predicted death or ED-related hospital admission, ED visits and ED-related admissions after adjustment for chronological age and sex. Application of the fixed model extended its evaluation to an older Singaporean outpatient population with demographic characteristics and assessment procedures distinct from both continuous NHANES and NHANES III. Prediction of ED visits and hospital admissions in CogAge provides a clinically relevant application beyond mortality prognosis. Population aging places increasing demands on acute care capacity and healthcare expenditure, strengthening the need for approaches that support anticipatory care^13^. Identifying older adults at increased risk could help prioritize clinical assessment, rehabilitation and follow-up before an acute presentation. The CogAge findings support investigating whether risk-equivalent age can contribute to these decisions.

An important question for geriatric practice is whether conventional frailty assessment alone provides prognostic information comparable to that of risk-equivalent age. The 22-item comorbidity index follows the deficit accumulation principle used in frailty indices and is itself incorporated into LinAge3^4,14^. In CogAge, this index predicted all three outcomes, whereas associations with clinician-assessed CFS did not reach statistical significance. In NHANES 2001-2002 participants aged 65-84 years, the comorbidity index and NHANES-derived CFS, evaluated individually, showed poorer discrimination and higher prediction error than chronological age across all three metrics. Full-input LinAge3 achieved C-indices of 0.73 in men and 0.75 in women, compared with 0.66 and 0.69 for chronological age and 0.58 and 0.57 for NHANES-derived CFS, respectively. Importantly, ΔLinAge3 also distinguished subsequent survival within both older age groups in men and women. These findings are consistent with our earlier NHANES comparisons of PCAge and LinAge with CFS^4^. Together, these findings highlight the limitations of frailty and comorbidity assessment alone for long-term mortality prediction and suggest that physiological measurements capture prognostically relevant variation among older adults of similar chronological age.

Clinical interpretation requires connecting prognosis with information that can guide assessment^15^. CFS summarizes overall frailty, while deficit accumulation indices quantify the burden of recorded health deficits. Reviewing those deficits can inform care, although the aggregate scores provide limited information about the physiological patterns contributing to estimated mortality risk. The LinAge framework links biomarker patterns to its mortality-based estimate and expresses risk on an age scale^1,4,5^. Component loadings and associations with physiological decline, disease and mortality provide a basis for interpreting these patterns^16^. This information may help identify potentially modifiable contributors to elevated risk and inform targeted assessment, although it does not establish the effects of intervening on those contributors.

Expressing risk in years may also facilitate communication with patients. As illustrated in Fig. 7, the age gap conveys the magnitude of the difference between risk-equivalent and chronological age, while the percentile indicates how unusual an individual’s estimate is among peers of similar age and the same sex. The illustrative organ-system profile suggests how future extensions of the risk-equivalent age framework could communicate different health risks on a common age scale using outcome-specific risk models.

An advantage of principal component-based clocks is that the covariance structure learned during model development can also be used to accommodate incomplete biomarker profiles. In LinAge3, PPCA uses this structure to estimate an individual’s position along the principal component axes from the available measurements^11^. Different measurement panels can therefore be accommodated within the same fixed clock.

In CogAge, reconstructing the withheld comorbidity index with PPCA lowered mean ΔLinAge3 by 3.2 years, nearly half the original gap, yet associations with all three clinical outcomes persisted. Differences in risk-equivalent age between individuals can therefore remain prognostically informative despite substantial shifts in absolute age estimates. This distinction is particularly relevant when interpreting changes in an individual’s risk-equivalent age across assessments with different measurement panels.

In NHANES 2001-2002, PPCA generally kept individual age estimates closer to their full-input values than training-mean imputation after 20 laboratory inputs were withheld. The difference was most apparent at older ages. Among participants aged 75-84 years, training-mean imputation shifted the estimated age by at least seven years in approximately one in five participants of either sex, compared with about 6% of men and 2% of women with PPCA. Across ages 18-84 years, the advantage of LinAge3 over chronological age alone remained significant after Holm adjustment for all three metrics in men and for the C-index alone in women, whether six or 20 laboratory inputs were withheld. Among participants aged 65-84 years, significant advantages were confined to men, with a higher C-index and lower Brier score after omission of six inputs and a lower Brier score after omission of 20 inputs. Age-specific discrepancies between predicted and observed mortality also highlight the importance of assessing calibration within clinically relevant subgroups^17^.

NHANES III provided an independent test of this approach under different measurement conditions. Despite the absence of NT-proBNP and five comorbidity items, the fixed model yielded an estimate for every examined participant aged 18-84 years and discriminated 18-year mortality better than chronological age alone in both sexes. Across this age range, mean predicted 18-year mortality was within 1.24 percentage points of observed mortality in each sex. Performance was similar in the full cohort and the subset with the most complete biomarker profiles. These findings suggest that the covariance structure estimated in continuous NHANES captured relationships among clinical measurements that remained informative in NHANES III despite differences in study populations, laboratory methods and measurement availability.

Among participants examined at ages 85-89 years, the comparison of LinAge3 with chronological age alone for 33-month mortality prediction was limited by the small number of deaths. Longer follow-up in NHANES III provided a complementary test of whether risk-equivalent age measured in later life was associated with survival to age 100. Baseline ΔLinAge3 was lower in future centenarians than in their matched peers, with the clearest difference observed among those examined in their seventies, more than two decades before age 100. Lower baseline ΔLinAge3 was also associated with lower mortality at attained ages 85-99 years, although the association was weaker than before age 85.

Several limitations should guide interpretation. The exploratory CogAge analyses involved a small cohort and limited event counts, constraining precision and assessment of model assumptions. Only five deaths occurred, and nonsignificant findings for falls or fractures and delirium do not exclude associations. Recruitment from a single geriatric outpatient service and the predominantly Chinese composition limit generalizability. The NHANES-derived CFS approximated clinical categories without clinician assessment, and the comorbidity index should not be treated as interchangeable with multidomain frailty indices. The systematic omission experiments in NHANES 2001-2002 and external validation in NHANES III addressed different patterns of input availability. Both surveys sampled community-dwelling populations in the United States. Further validation is needed in clinical settings where the decision to order a test may itself reflect a patient’s health^18^. We did not intend to benchmark imputation techniques exhaustively and acknowledge that comparison with training-mean imputation also does not establish superiority over other approaches to missing predictors.

Larger and more diverse studies should benchmark LinAge3 against the electronic frailty index^19^ and multidomain frailty indices to establish comparative and incremental prognostic value. Prospective studies should examine whether incorporating risk-equivalent age and its physiological contributions into clinical assessment improves risk communication and care planning. Ultimately, randomized controlled trials will be needed to determine whether interventions targeting potentially modifiable contributors to elevated risk-equivalent age improve patient outcomes and whether reductions in risk-equivalent age reflect those benefits. Such evidence would support a precision geroscience approach to clinical care.

## Methods

### Study design and participants

#### Continuous NHANES cohort

Continuous NHANES comprises nationally representative cross-sectional surveys of the civilian noninstitutionalized United States population using stratified multistage probability sampling. We used publicly available, de-identified interview, examination and laboratory data from adults aged 18-84 years^20^. The 1999-2000 wave, comprising 1,780 men and 1,911 women, was used for model development, and the 2001-2002 wave for independent validation. Mortality status and follow-up duration were obtained from the National Center for Health Statistics (NCHS) public-use files linked to the National Death Index^21^. Follow-up extended from baseline examination to death or December 31, 2019. Participants who died from accidental causes were excluded. In NHANES 2001-2002, 4,193 participants (2,020 men and 2,173 women) were eligible for mortality analysis. All 4,193 participants had available values for 56 of the 58 LinAge3 inputs. The comorbidity index could not be calculated for 120 participants and the self-health index could not be calculated for two others. The remaining 4,071 participants (1,959 men and 2,112 women) had complete baseline profiles and were included in the omission experiments.

#### NHANES III cohort

For external validation, we used baseline interview, examination and laboratory data from NHANES III (1988-1994)^22^. The primary analysis included adults aged 18-84 years at examination. For this age group, Supplementary Table 9 summarizes baseline characteristics, the number included in the mortality analysis and the number of deaths within 18 years in each of the three NHANES cohorts. Participants aged 85-89 years were evaluated separately because their ages exceeded the model’s development range. The availability of each of the 58 inputs was assessed within each age group (Supplementary Table 10). Mortality analyses were restricted to participants eligible for linkage to the 2019 public-use mortality file^23^, with follow-up beginning at examination. As in NHANES 2001-2002, participants whose underlying cause of death was an accident were excluded from the 18-year and 33-month mortality prediction analyses. The protocols for NHANES III and continuous NHANES received institutional review board approval, and participants provided written informed consent.

#### CogAge cohort

CogAge is an ongoing prospective cohort of adults aged 65 years or older recruited from geriatric medicine outpatient clinics at Singapore General Hospital between January 15, 2024, and March 19, 2025 (Supplementary Fig. 6). Participants with mild dementia were eligible, whereas those with moderate or severe dementia were excluded. Additional exclusion criteria were non-ambulatory status, total blindness, complete hearing loss, inability to speak, a history of autoimmune rheumatic disease, current use of immunosuppressants or immunotherapy, traumatic brain injury within the preceding year, acute infection within the preceding week and vaccination within the preceding month. Written informed consent was obtained from each participant or their legal guardian. The study was approved by the SingHealth Centralized Institutional Review Board (CIRB reference 2023/2485). Reporting of the CogAge cohort was guided by the Strengthening the Reporting of Observational Studies in Epidemiology (STROBE) recommendations for cohort studies^24^.

At the baseline study visit, information on demographic characteristics, general health, daily functioning and medical history was obtained through interviewer-administered questionnaires and a same-day review of participants’ routine clinical records. Subsequent mortality, ED visits, hospital admissions resulting from these visits, falls, fractures and delirium were ascertained from clinical events and diagnoses documented in electronic medical records through annual reviews. Falls and fractures were included regardless of hospital admission. Outcome data for the present analysis were extracted on October 9, 2026.

### Clinical frailty and health indices

In continuous NHANES, CFS grades were derived from questionnaire responses on physical functioning, health-related limitations and leisure-time physical activity. Scores were assigned hierarchically, with greater functional impairment taking precedence. Inability to perform all four assessed basic activities – walking between rooms, transferring into or out of bed, eating or drinking, and dressing – corresponded to grade 7, whereas inability to perform one to three corresponded to grade 6. In the absence of basic activity incapacity, inability to manage money, perform household chores or prepare meals corresponded to grade 5. Other functional difficulties or health-related limitations corresponded to grade 4. Participants without functional limitations were assigned grade 3 if inactive or a combined grade 1-2 category, numerically coded as 2, if they reported moderate or vigorous activity. Grades 8-9 were not assigned. Scores were assigned only when the available responses were sufficient to determine the category, accounting for continuous NHANES questionnaire skip rules. This questionnaire-derived measure approximated CFS categories without clinician assessment. Comparisons were restricted to participants aged 65-84 years.

In CogAge, clinical frailty was assessed by a clinician at baseline using the nine-point CFS, which summarizes overall fitness and frailty based on clinical judgment of health status, cognition and functional dependence^25,26^.

Comorbidity burden was quantified using a 22-item index based on our previously described continuous NHANES comorbidity index^4^, with congestive heart failure replacing overnight hospitalization. Each item was coded as present (1) or absent (0), and the index was calculated as the sum of positive items divided by 22. Possible scores ranged from 0 to 1, with higher values indicating greater comorbidity burden. This approach follows the deficit accumulation principle used in frailty indices^14^. In NHANES III, the comorbidity index was calculated as the number of positive items divided by the 17 items available in that survey. In both NHANES 2001-2002 and NHANES III, the entire comorbidity index was treated as missing if any applicable questionnaire response was missing, unknown or refused. In NHANES 2001-2002, participants with a missing comorbidity index were excluded from the omission experiments. In NHANES III, missing comorbidity indices were estimated from the remaining inputs using PPCA.

In CogAge, all 22 items from the continuous NHANES index were ascertained from baseline questionnaires and electronic health records, with adaptations to the coding of individual items. Recorded ischemic heart disease was used to code both the coronary heart disease and angina items, and chronic obstructive pulmonary disease was used to code both the emphysema and chronic bronchitis items. The overweight item was coded positive for a body mass index ≥ 23 kg/m^2 27^, and baseline dementia was used as a proxy for cognitive impairment.

The self-health index combined self-rated general health with reported change in health over the preceding year, as previously described^4^. General health was scored as 0 for good or better, 2 for fair and 4 for poor. This score was multiplied by 0.5 for improved health, 1 for unchanged health and 2 for worsening health. In NHANES III, change in health over the preceding year was unavailable. The self-health index was scored as zero for participants who rated their health as good, very good or excellent and was treated as missing when self-rated health was fair, poor or unknown.

Smoking exposure was represented by a four-level score. In continuous NHANES and NHANES III, serum cotinine concentrations of < 10, 10 to < 100, 100 to < 200 and ≥ 200 ng/mL were assigned scores of 0, 1, 2 and 3, respectively^4^. In NHANES III, reported cigarette consumption was used when serum cotinine was unavailable and consumption could be categorized. In CogAge, where serum cotinine was not measured, reported cigarette consumption was used as a proxy for nicotine exposure^28^. Scores of 0, 1, 2 and 3 corresponded to reported consumption of 0, 1-5, 6-9 and ≥ 10 cigarettes per day, respectively.

### LinAge3 development and calculation

LinAge3 was developed by adapting the principal component-based survival-modeling framework previously described for PCAge and LinAge^4^ and subsequently refined in LinAge2^5^. The LinAge3 model combined PPCA with sex-specific Cox proportional hazards regression to estimate risk-equivalent age. PPCA enabled component scores to be estimated directly from available measurements without prior imputation of individual missing inputs^11^.

LinAge3 retained the clinical input set used in LinAge2, excluding the healthcare utilization index because its interpretation depends on the healthcare system. The PPCA input matrix comprised 58 variables spanning laboratory measurements, physiological measures and derived health indices, with the index adaptations described above. Chronological age was included separately in the mortality models.

In NHANES III and continuous NHANES (1999-2002), we used survey-reported low-density lipoprotein cholesterol (LDL-C) values whenever available. For participants without survey-reported LDL-C values, we calculated LDL-C using the Sampson equation^29^, provided that measured concentrations of total cholesterol, high-density lipoprotein cholesterol and triglycerides were available.

Preprocessing adapted the transformation and outlier-handling procedures used in LinAge2^5^. Selected skewed inputs were natural-log transformed. Inputs were then standardized using sex-specific means and standard deviations from participants aged 18-40 years in the development cohort. Standardized values were clipped to the interval −6 to 6 to limit the influence of extreme observations. The comorbidity index, self-health index, smoking score and absolute basophil count were exempt from standardization and clipping.

Separate PPCA models were fitted for men and women using complete preprocessed profiles from the development cohort without further mean centering. All 58 latent dimensions were retained, with dimensionality reduction deferred to mortality-based component selection. Models were initialized using singular value decomposition and fitted by expectation-maximization. Component scores were aligned to the initial principal component basis through orthogonal rotation, rescaling and fixed sign adjustments.

Principal component selection used sex-specific elastic-net Cox regression with a penalty parameter of 0.1 and an L1 ratio of 0.25. Components with absolute penalized coefficients > 0.001 were retained, after which components numbered above 40 were excluded. The selected components, 10 in men and 14 in women, were combined with chronological age and the comorbidity index in sex-specific unpenalized Cox models. The comorbidity index therefore contributed through both the component representation and a separate mortality-model covariate. A separate age-only Cox model was fitted for each sex to provide the reference for conversion to years.

Following the previously described conversion of mortality-model predictions to an age scale^4,5^, LinAge3 for each participant i was calculated as:

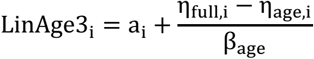

where a_i_ is chronological age, η_full,i_ and η_age,i_ are the centered log partial hazards from the corresponding sex-specific multivariable and age-only models, respectively, and β_age_ is the chronological-age coefficient from the age-only model.

Centering references were fixed from the development cohort. The age difference, ΔLinAge3, was defined as LinAge3 minus chronological age. Positive values indicate that an individual is biologically older than their chronological age, whereas negative values indicate that they are biologically younger.

### Handling unavailable inputs

Within each sex, the same fixed PPCA model was used to handle inputs that were missing at baseline or deliberately withheld in the omission analyses. Component scores were estimated as conditional posterior means given the available inputs. When the comorbidity index was missing or deliberately withheld, its conditional mean was estimated from the remaining inputs. Because the index is a proportion, estimates outside the range 0-1 were set to the nearest boundary before use in the separate comorbidity term of the Cox model. For any true index value within this range, replacing an out-of-range estimate with the nearest boundary reduces both absolute and squared imputation error. All preprocessing and model parameters were fixed before validation and clinical application.

In the NHANES 2001-2002 omission experiments, selected inputs were withheld after preprocessing. For individual age estimates, PPCA was compared with training-mean imputation, which replaced each withheld input with its corresponding development-cohort mean at the PPCA input stage. Both approaches used the same subsequent LinAge3 calculation.

No baseline NT-proBNP measurements were available in NHANES III. For C-reactive protein concentrations below the assay detection limit of 0.30 mg/dL, the survey-reported value of 0.21 mg/dL was retained.

In CogAge, laboratory results reported only as above or below a reporting limit were assigned numerical values before preprocessing. Alanine aminotransferase < 5 U/L and NT-proBNP < 50 pg/mL were entered as 4 U/L and 49 pg/mL, respectively. Vitamin B12 > 1107 pmol/L and folate > 50.5 nmol/L were entered as 1108 pmol/L and 51 nmol/L, respectively. Urine albumin < 7 mg/L or > 900 mg/L was entered as 6.9 mg/L or 901 mg/L, respectively. Urine albumin-to-creatinine ratios were recalculated from the component measurements. Naturally missing inputs in CogAge were retained as missing and handled by the fixed PPCA model using baseline measurements alone.

### Seven-year reference interval

A seven-year interval was used to contextualize changes in individual NHANES 2001-2002 estimates and to express HRs for mortality before age 100 in NHANES III and for clinical outcomes in CogAge. This approximated one MRDT in Singapore, defined as the age interval over which population mortality rates double.

MRDT was estimated using 2025 Singapore resident age-specific death rates in five-year groups from 40-44 to 85-89 years, represented by their midpoint ages^30^. Under a Gompertz model, the natural logarithm of the mortality rate was regressed on age using ordinary least squares:

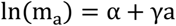

where m_a_ denotes the mortality rate at age a, α is the intercept and γ is the age-related increase in log mortality. The fitted mortality slope was γ = 0.102 year^-1^ (95% CI 0.099 to 0.106; R^2^ = 0.998). Using the unrounded slope, the estimated MRDT was:

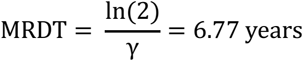

The estimated MRDT was rounded to seven years.

### NHANES 2001-2002 validation

The NHANES 2001-2002 validation analyses were performed separately in men and women. All omission experiments were conducted in the same 4,071 participants with complete baseline profiles. Analyses of individual estimate stability used six age groups spanning 18-34, 35-44, 45-54, 55-64, 65-74 and 75-84 years.

#### Stability of individual estimates

Twenty laboratory inputs were selected using clinical experience and feedback from clinical and academic collaborators on measurement availability. These were organized into nine biomarker groups (Supplementary Fig. 1a-i). We evaluated omission of each biomarker group separately, all 20 inputs simultaneously, and a selected combination of six inputs comprising urine albumin, urine creatinine, urine albumin-to-creatinine ratio, NT-proBNP, LDH and uric acid. Additional analyses omitted the comorbidity index alone, the self-health index alone, both indices together, or both indices together with the six laboratory inputs.

For each participant, the full-input reference estimate was calculated using all 58 baseline inputs. Selected inputs were then withheld after preprocessing, and LinAge3 was recalculated. MAE was calculated as the mean absolute difference between recalculated and reference estimates. We also calculated the proportion of participants with an absolute difference ≥ 7 years, applying the threshold before rounding.

Following omission of all 20 inputs, PPCA and training-mean imputation were compared using paired differences in MAE and in the proportion with errors ≥ 7 years. Differences were calculated as PPCA minus training-mean imputation, with negative values favoring PPCA. Pointwise 95% percentile CIs were obtained from 10,000 participant bootstrap resamples within each sex and age group, using shared resamples across methods. Paired MAE differences were assessed using two-sided approximate Wald tests, with standard errors calculated as the standard deviation of the bootstrap differences. Differences in the proportions with absolute errors of at least seven years were assessed using exact two-sided McNemar tests based on discordant participant counts.

Holm adjustment was applied separately within each sex across 12 comparisons^31^, comprising six MAE and six ≥ 7-year error comparisons. The 14 omission patterns were summarized descriptively using MAEs and pointwise 95% percentile intervals from 10,000 participant bootstrap resamples within each sex and age group.

#### Mortality prediction

Mortality prediction was evaluated over 216 months using full-input LinAge3 and estimates obtained after separately omitting the comorbidity index, six laboratory inputs or all 20 selected laboratory inputs. Comparators were chronological age and the comorbidity index. Analyses were repeated in a subset of 745 participants aged 65-84 years with NHANES-derived CFS scores, allowing comparison with CFS.

Comparator mortality risks were estimated using separate sex-specific unpenalized Cox models, each containing a single predictor and fitted in NHANES 1999-2000 using development-cohort scaling. Comparators for the full age range were fitted in participants aged 18-84 years. For the older-subset comparisons, age, comorbidity index and CFS models were fitted in the same CFS-available development subset aged 65-84 years, comprising 387 men and 360 women. Ties were handled using Efron’s method and baseline cumulative hazards were estimated using Breslow’s method. The LinAge3 mortality models remained fixed without recalibration. Predicted mortality probability at 216 months was calculated as:

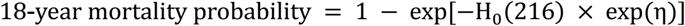

where H₀(216) is the estimated baseline cumulative hazard at 216 months and η is the model linear predictor.

Performance was assessed using Uno’s C-index^32^, cumulative/dynamic AUROC^33^ and Brier score^34^. All three metrics incorporated inverse-probability-of-censoring weighting, with censoring survival estimated by reverse Kaplan-Meier within each sex and analysis age range. The C-index included deaths occurring at the 216-month horizon.

Pointwise 95% percentile CIs were obtained from 2,000 paired participant bootstrap resamples within each sex and analysis age range. For each paired comparison, both predictors were evaluated in the same participants using shared bootstrap resamples, and censoring weights were re-estimated in each resample. Paired differences were evaluated using two-sided approximate Wald tests with bootstrap standard errors. Each measure was compared with chronological age, and the six- and 20-input omission conditions were additionally compared with full-input LinAge3. Differences were calculated as model minus reference for C-index and AUROC and reference minus model for Brier score, so that positive values consistently indicated better performance.

Holm adjustment was applied separately within each sex to two families. Comparisons with chronological age comprised 33 tests across the two age ranges and three metrics. Comparisons with full-input LinAge3 comprised 12 tests across the two omission conditions, two age ranges and three metrics.

Calibration was assessed in all 4,071 participants, including all 750 aged 65-84 years irrespective of CFS availability. Analyses were performed separately for men and women, overall and within each of the six baseline age groups. NHANES survey weights were not applied. Within each group, individual predicted probabilities of death by 18 years were averaged using full inputs and after separately omitting the comorbidity index, six laboratory inputs or all 20 selected laboratory inputs. Observed mortality was estimated as one minus Kaplan-Meier survival at 216 months, including deaths through that month. The calibration gap was calculated as mean predicted minus observed mortality and expressed in percentage points.

Pointwise 95% CIs for calibration gaps were obtained from 2,000 participant bootstrap resamples drawn with replacement within each sex. In each resample, observed and mean predicted mortality were evaluated in the same participants across all four input conditions. Interval limits were based on the 2.5th and 97.5th percentiles. Among men aged 75-84 years, follow-up ended before 216 months while estimated survival remained above zero in 3 of 2,000 bootstrap resamples. All resamples were retained, with 18-year mortality in the affected resamples bounded below by estimated mortality at the last observed follow-up and above by 100%.

#### Survival stratification within age groups

Survival was compared between low- and high-score groups for ΔLinAge3, the comorbidity index and, at ages 65-84 years, NHANES-derived CFS. Of the 4,071 participants with complete baseline profiles, 3,321 were aged 18-64 years and 750 were aged 65-84 years. Of the latter, 745 had calculable NHANES-derived CFS scores and were included in comparisons of all three measures. These analyses therefore included 4,066 participants overall before grouping by score.

The 25th and 75th percentiles were calculated by linear interpolation of unrounded scores within each measure, sex, age group and analysis cohort. Low and high groups comprised scores at or below the 25th percentile and at or above the 75th percentile, respectively^4^. Tied scores were retained and intermediate values were excluded.

Kaplan-Meier curves described survival through 216 months, with pointwise 95% CIs calculated using Greenwood variance and a log-log transformation. Log-rank tests compared low- and high-score groups within each measure, sex and age group without adjustment for residual age differences. Holm adjustment covered 14 comparisons per sex, comprising ΔLinAge3 and comorbidity index in six age groups and CFS in the two oldest groups.

### NHANES III validation

#### Mortality prediction

The fixed sex-specific LinAge3 models were applied to available baseline measurements using the 17-item comorbidity index. Mortality prediction was assessed separately in men and women over 18 years at ages 18-84 years and over 33 months at ages 85-89 years. The 33-month horizon was selected to approximate the longest follow-up in CogAge. LinAge3 was compared with the sex-specific chronological age model in the same participants, using each model’s development cohort baseline hazard. Analyses were unweighted and included deaths through the month of the relevant horizon.

Uno’s C-index, cumulative/dynamic AUROC, Brier score and calibration gap were calculated as described for NHANES 2001-2002. Pointwise 95% percentile CIs were obtained from 2,000 paired participant bootstrap resamples within each sex and age group, with censoring weights re-estimated in each resample. All censoring weights were equal to 1 because mortality status was known for every participant through the relevant prediction horizon. Two-sided *P* values for comparisons with chronological age were calculated from centered bootstrap differences with a plus-one correction.

#### Profile completeness and comorbidity index omission

At ages 18-84 years, mortality performance and calibration were compared between the full mortality cohort (*n* = 16,656) and its near-complete subset (*n* = 2,009) for whom NT-proBNP was the only unavailable input. Both groups were evaluated using the same fixed LinAge3 model and 17-item comorbidity index. Bootstrap resampling within each sex preserved the overlap between the full cohort and its subset. Differences were assessed using two-sided Wald tests with bootstrap standard errors. Holm adjustment was applied separately to two sets of six comparisons across the two sexes. The first comprised C-index, AUROC and Brier score, and the second comprised mean predicted mortality, observed mortality and calibration gap.

In a separate paired analysis restricted to the 15,812 participants whose 17-item comorbidity index could be calculated from questionnaire responses, mortality performance and calibration were compared before and after withholding the index. Following omission, component scores and the comorbidity index were estimated from the remaining inputs using PPCA. Estimates of the index were bounded to the range of 0 to 1 before use in the separate comorbidity term of the Cox model. Pointwise 95% CIs were obtained from 2,000 paired participant bootstrap resamples within each sex.

#### Survival to age 100

Survival to age 100 was assessed in 17,179 NHANES III participants aged 18-89 years at examination with linked mortality follow-up through December 31, 2019. Age at examination was expressed in completed years for calculation of ΔLinAge3. Attained age during follow-up was calculated as the sum of age at examination and follow-up duration, both in months. Participants were classified as having reached age 100 if their attained age at death or at the end of follow-up was at least 1,200 months. Deaths from any cause before age 100 were counted as events, and participants presumed alive below age 100 at the end of follow-up were censored.

During follow-up, 114 participants were classified as having reached age 100. For the matched comparison, participants had to be old enough at examination to turn 100 by December 31, 2019, even if examined on the last possible date of their survey phase. This rule was applied to centenarians and potential controls alike. The 2,171 participants eligible for matching included 106 of the 114 centenarians. Within strata defined by sex, survey phase and baseline age group (70-79, 80-84 or 85-89 years), centenarians were matched 1:1 without replacement to peers who died before age 100 and whose ages at examination differed by no more than six months. Within each stratum, pairs were assigned jointly to maximize the number matched and then minimize the sum of absolute age differences within pairs. Ties between equally optimal assignments were resolved using a fixed random seed. Paired differences in baseline ΔLinAge3 were calculated by subtracting the matched peer’s value from that of the participant who reached age 100. Mean paired differences and 95% CIs were calculated overall, within each age group and for ages 80-89 years combined. Two-sided paired *t* tests were used.

In the full cohort, mortality before age 100 was modeled using unweighted, sex-stratified Cox models with attained age as the time scale. Participants entered at their age at examination and were followed until death, their 100th birthday or December 31, 2019, whichever came first. Three deaths recorded at zero months were assigned half a month of follow-up. Tied event times were handled using Breslow’s method. One model estimated the overall HR per seven-year decrease in baseline ΔLinAge3. A second model included an interaction between baseline ΔLinAge3 and attained age group (below 85 versus 85-99 years) to estimate age-specific HRs. The interaction was tested by comparing the two models using a likelihood-ratio test with one degree of freedom. The 95% CIs for HRs were obtained from 1,000 bootstrap refits. For each sex and baseline age (75, 80 or 85 years), the interaction model was used to estimate the probability of surviving from that age to 100 across baseline ΔLinAge3 values. Pointwise 95% CIs for these probabilities were obtained from 2,000 bootstrap refits. In both bootstrap analyses, participants were resampled within sex.

Because participants presumed alive at exceptionally advanced ages may include individuals whose deaths were not ascertained through mortality linkage^35^, we conducted a sensitivity analysis. Of the 114 participants classified as having reached age 100, we excluded the 49 who were presumed alive on December 31, 2019. These included 42 of the 106 originally matched centenarians. Of the remaining 65 centenarians, 64 met the eligibility criteria for matching. We repeated the matching procedure and paired comparisons, refitted both sex-stratified Cox models in the remaining 17,130 participants and re-estimated the probabilities of reaching age 100. The same bootstrap procedures as in the primary analysis were used to obtain 95% CIs for HRs and survival probabilities.

### CogAge analysis

Continuous baseline variables were summarized as mean ± standard deviation and categorical variables as number (%). Distributions of ΔLinAge3 by subsequent outcome status were summarized using medians and IQRs.

Time-to-event analyses examined death or ED-related hospital admission as a composite outcome, first ED visit and first ED-related hospital admission. Time was measured from baseline to the first occurrence of each outcome. Participants without the outcome were censored at the last date through which their outcome status was verified, no later than October 9, 2026. Nonfatal outcomes were analyzed using cause-specific Cox models, with death treated as a competing event and follow-up censored at death. Descriptive follow-up duration was calculated from baseline to death or the last verified follow-up date, irrespective of earlier nonfatal events.

Each outcome was evaluated in four separate Firth-penalized Cox models containing ΔLinAge3, clinician-assessed CFS, the comorbidity index or ΔLinAge3 recalculated after omission of the observed comorbidity index^36^. All models adjusted for chronological age and sex to assess prognostic associations beyond these demographic factors. Continuous predictors were modeled linearly and ties were handled using Breslow’s method. HRs were expressed per seven-year increase in either ΔLinAge3 measure, one-point increase in CFS and 0.1-unit increase in the comorbidity index. HRs were reported with pointwise 95% profile penalized-likelihood CIs. Two-sided *P* values were calculated using penalized likelihood-ratio tests.

Proportional hazards were assessed using scaled Schoenfeld residuals from corresponding unpenalized Cox models^37^. No evidence of violation was detected in the reported models. ΔLinAge3 estimates calculated before and after omission of the observed comorbidity index were compared using the mean paired difference and Pearson’s correlation coefficient. CFS and the observed comorbidity index were retained as clinical comparators.

Baseline ΔLinAge3 was compared according to subsequent mortality, any fall or fracture and delirium using exact two-sided Mann-Whitney U tests. The mean ΔLinAge3 among the five participants who died was also compared with means from 10,000 independent random samples of five participants drawn uniformly from the full cohort without replacement within each sample. The one-sided Monte Carlo *P* value was calculated as:

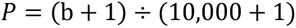

where b was the number of sampled means at least as high as the observed mean^38^. These group comparisons were unadjusted for covariates or follow-up duration.

CogAge outcome analyses were exploratory and were not adjusted for multiple testing.

### Statistical software

Tests were two-sided unless stated otherwise. Analyses used R version 4.5.3 with the coxphf and survival packages and Python version 3.12.3.

## Supporting information

Supplementary Information_Version 2

## Data availability

Survey data from NHANES III (1988-1994)^22^ and continuous NHANES (1999-2002)^20^, together with the corresponding 2019 public-use linked mortality files, are available from the United States National Center for Health Statistics^21,23^. Singapore resident age-specific death rates are publicly available from the Singapore Department of Statistics^30^. CogAge participant-level data are not publicly available to protect participant privacy and confidentiality.

## Code availability

Custom scripts used for data processing, statistical analyses and figure generation are available from the corresponding authors upon reasonable request. The LinAge3 implementation used in this study is proprietary software provided by the National University of Singapore. The source code and trained model parameters are not available for distribution. To facilitate independent verification, researchers may request access to the fixed software version used in this study through a secure hosted interface. This interface allows researchers to calculate LinAge3 for user-supplied biomarker profiles, including incomplete profiles. Access is accompanied by methodological documentation and example inputs and outputs, and is subject to reasonable conditions protecting intellectual property. Requests for access should be directed to J.G.

## Acknowledgements

CogAge was supported by the SingHealth Duke-NUS Academic Medicine Start-Up Grant for Translational Research (AM/SU088/2023). This research was also supported by the National University of Singapore (NUS) Academic Health Programme Fund (FY25 AHP/04/Ageing/01), awarded to S.F. and J.G. S.F. is additionally supported by the Academic Fellowship Scheme of the NUS Medicine Clinician Scientist Development Unit and the National University Health System Clinician Scientist Programme (NCSP 3.0).

## Author contributions

S.F. and J.G. conceived and designed the study. S.F., Y.E.C., D.D.L., A.A.N. and J.G. analyzed and interpreted the data. R.G. supported LinAge3 software implementation, server access and hosting. S.F., L.C., L.C.A., T.C., J.G.Y., D.C.C.S. and X.H. collected, preprocessed and managed the data. S.F. and J.G. drafted, revised and finalized the manuscript.

## References

1 Fong, S., Koh, W. P. & Gruber, J. Reframing biological age as risk-equivalent age. Nat Aging 6, 2–5 (2026). 10.1038/s43587-025-01038-2

2 Liu, Z. et al. A new aging measure captures morbidity and mortality risk across diverse subpopulations from NHANES IV: A cohort study. PLoS Med 15, e1002718 (2018). 10.1371/journal.pmed.1002718

3 Agrawal, S., Makuch, S. & Swadzba, J. Machine Learning Models for Biological Age Estimation From Routine Blood Biomarkers: Systematic Review and Quality Assessment. J Med Internet Res 28, e107121 (2026). 10.2196/107121

4 Fong, S. et al. Principal component-based clinical aging clocks identify signatures of healthy aging and targets for clinical intervention. Nat Aging 4, 1137–1152 (2024). 10.1038/s43587-024-00646-8

5 Fong, S., Denisov, K. A., Nefedova, A. A., Kennedy, B. K. & Gruber, J. LinAge2: providing actionable insights and benchmarking with epigenetic clocks. NPJ Aging 11, 29 (2025). 10.1038/s41514-025-00221-4

6 Lu, J. K. et al. The association between blood biological age at rehabilitation admission and physical activity during rehabilitation in geriatric inpatients: RESORT. Geroscience 46, 4505–4515 (2024). 10.1007/s11357-024-01152-w

7 Lane, E. et al. Deep biomarkers of human aging: Application of deep neural networks to biomarker development. Aging (Albany NY) 8, 1021–1033 (2016). 10.18632/aging.100968

8 Bortz, J. et al. Biological age estimation using circulating blood biomarkers. Commun Biol 6, 1089 (2023). 10.1038/s42003-023-05456-z

9 Liu, H. et al. Dataset-Agnostic Biological Age Calculator and Predictions of Mortality in NHANES (1999-2010), UK Biobank (2006-2010), and Dalian Heart Failure (2015-2023) Cohorts: Development and Validation Study. JMIR Form Res 10, e95321 (2026). 10.2196/95321

10 Hoogland, J. et al. Handling missing predictor values when validating and applying a prediction model to new patients. Stat Med 39, 3591–3607 (2020). 10.1002/sim.8682

11 Tipping, M. E. & Bishop, C. M. Probabilistic principal component analysis. J R Stat Soc Series B Stat Methodol 61, 611–622 (1999). 10.1111/1467-9868.00196

12 Nijman, S. W. J. et al. Real-time imputation of missing predictor values in clinical practice. Eur Heart J Digit Health 2, 154–164 (2021). 10.1093/ehjdh/ztaa016

13 Ministry of Health Singapore. Speech by Mr Ong Ye Kung, Minister for Health and Coordinating Minister for Social Policies, at the Ministry of Health Committee of Supply Debate 2026, on 5 March 2026, <https://www.moh.gov.sg/newsroom/speech-by-mr-ong-ye-kung--minister-for-health-and-coordinating-minister-for-social-policies--at-the-ministry-of-health-committee-of-supply-debate-2026--on-5-march-2026/> (2026).

14 Searle, S. D., Mitnitski, A., Gahbauer, E. A., Gill, T. M. & Rockwood, K. A standard procedure for creating a frailty index. BMC Geriatr 8, 24 (2008). 10.1186/1471-2318-8-24

15 Kroemer, G. et al. From geroscience to precision geromedicine: Understanding and managing aging. Cell 188, 2043–2062 (2025). 10.1016/j.cell.2025.03.011

16 Fong, S. et al. SG70: a deeply phenotyped Asian aging resource integrating life-course epidemiology, biological aging and intrinsic capacity. medRxiv (2026). 10.64898/2026.11.28.26369196

17 Riley, R. D. et al. Evaluation of clinical prediction models (part 2): how to undertake an external validation study. BMJ 384, e074820 (2024). 10.1136/bmj-2023-074820

18 Agniel, D., Kohane, I. S. & Weber, G. M. Biases in electronic health record data due to processes within the healthcare system: retrospective observational study. BMJ 361, k1479 (2018). 10.1136/bmj.k1479

19 Clegg, A. et al. Development and validation of an electronic frailty index using routine primary care electronic health record data. Age Ageing 45, 353–360 (2016). 10.1093/ageing/afw039

20 Centers for Disease Control and Prevention (CDC). National Center for Health Statistics (NCHS). National Health and Nutrition Examination Survey Data. (U.S. Department of Health and Human Services, Centers for Disease Control and Prevention, Hyattsville, MD, 1999-2002). https://wwwn.cdc.gov/nchs/nhanes/Default.aspx

21 National Center for Health Statistics Division of Analysis and Epidemiology. Continuous NHANES Public-use Linked Mortality Files, 2019. (National Center for Health Statistics, Hyattsville, MD, 2022). https://www.cdc.gov/nchs/linked-data/mortality-files/index.html

22 National Center for Health Statistics. Third National Health and Nutrition Examination Survey (NHANES III), 1988-1994. (U.S. Department of Health and Human Services, Centers for Disease Control and Prevention, Hyattsville, MD, 1997). https://wwwn.cdc.gov/nchs/nhanes/nhanes3/DataFiles.aspx

23 National Center for Health Statistics Division of Analysis and Epidemiology. NHANES III Public-use Linked Mortality Files, 2019. (National Center for Health Statistics, Hyattsville, MD, 2022). https://www.cdc.gov/nchs/linked-data/mortality-files/index.html

24 von Elm, E., et al. The Strengthening the Reporting of Observational Studies in Epidemiology (STROBE) statement: guidelines for reporting observational studies. PLoS Med 4, e296 (2007). 10.1371/journal.pmed.0040296

25 Rockwood, K. et al. A global clinical measure of fitness and frailty in elderly people. CMAJ 173, 489–495 (2005). 10.1503/cmaj.050051

26 Rockwood, K. & Theou, O. Using the Clinical Frailty Scale in Allocating Scarce Health Care Resources. Can Geriatr J 23, 210–215 (2020). 10.5770/cgj.23.463

27 WHO Expert Consultation. Appropriate body-mass index for Asian populations and its implications for policy and intervention strategies. Lancet 363, 157–163 (2004). 10.1016/S0140-6736(03)15268-3

28 O’Connor, R. J. et al. Changes in nicotine intake and cigarette use over time in two nationally representative cross-sectional samples of smokers. Am J Epidemiol 164, 750–759 (2006). 10.1093/aje/kwj263

29 Sampson, M. et al. A New Equation for Calculation of Low-Density Lipoprotein Cholesterol in Patients With Normolipidemia and/or Hypertriglyceridemia. JAMA Cardiol 5, 540–548 (2020). 10.1001/jamacardio.2020.0013

30 Singapore Department of Statistics. Age-Specific Death Rates, Annual. (Singapore Department of Statistics, Singapore, 2026). https://tablebuilder.singstat.gov.sg/table/TS/M810141

31 Holm, S. A Simple Sequentially Rejective Multiple Test Procedure. Scand J Stat 6, 65–70 (1979).

32 Uno, H., Cai, T., Pencina, M. J., D’Agostino, R. B. & Wei, L. J. On the C-statistics for evaluating overall adequacy of risk prediction procedures with censored survival data. Stat Med 30, 1105–1117 (2011). 10.1002/sim.4154

33 Blanche, P., Dartigues, J. F. & Jacqmin-Gadda, H. Estimating and comparing time-dependent areas under receiver operating characteristic curves for censored event times with competing risks. Stat Med 32, 5381–5397 (2013). 10.1002/sim.5958

34 Gerds, T. A. & Schumacher, M. Consistent estimation of the expected Brier score in general survival models with right-censored event times. Biom J 48, 1029–1040 (2006). 10.1002/bimj.200610301

35 National Center for Health Statistics. The Linkage of National Center for Health Statistics Survey Data to the National Death Index — 2019 Linked Mortality File (LMF): Linkage Methodology and Analytic Considerations. (National Center for Health Statistics, Hyattsville, MD, 2022).

36 Heinze, G. & Schemper, M. A solution to the problem of monotone likelihood in Cox regression. Biometrics 57, 114–119 (2001). 10.1111/j.0006-341x.2001.00114.x

37 Grambsch, P. M. & Therneau, T. M. Proportional hazards tests and diagnostics based on weighted residuals. Biometrika 81, 515–526 (1994). 10.1093/biomet/81.3.515

38 Phipson, B. & Smyth, G. K. Permutation P-values should never be zero: calculating exact P-values when permutations are randomly drawn. Stat Appl Genet Mol Biol 9, Article39 (2010). 10.2202/1544-6115.1585

