## Supplementary Information_Version 2 for "Clinical evaluation of risk-equivalent age with incomplete biomarker profiles"

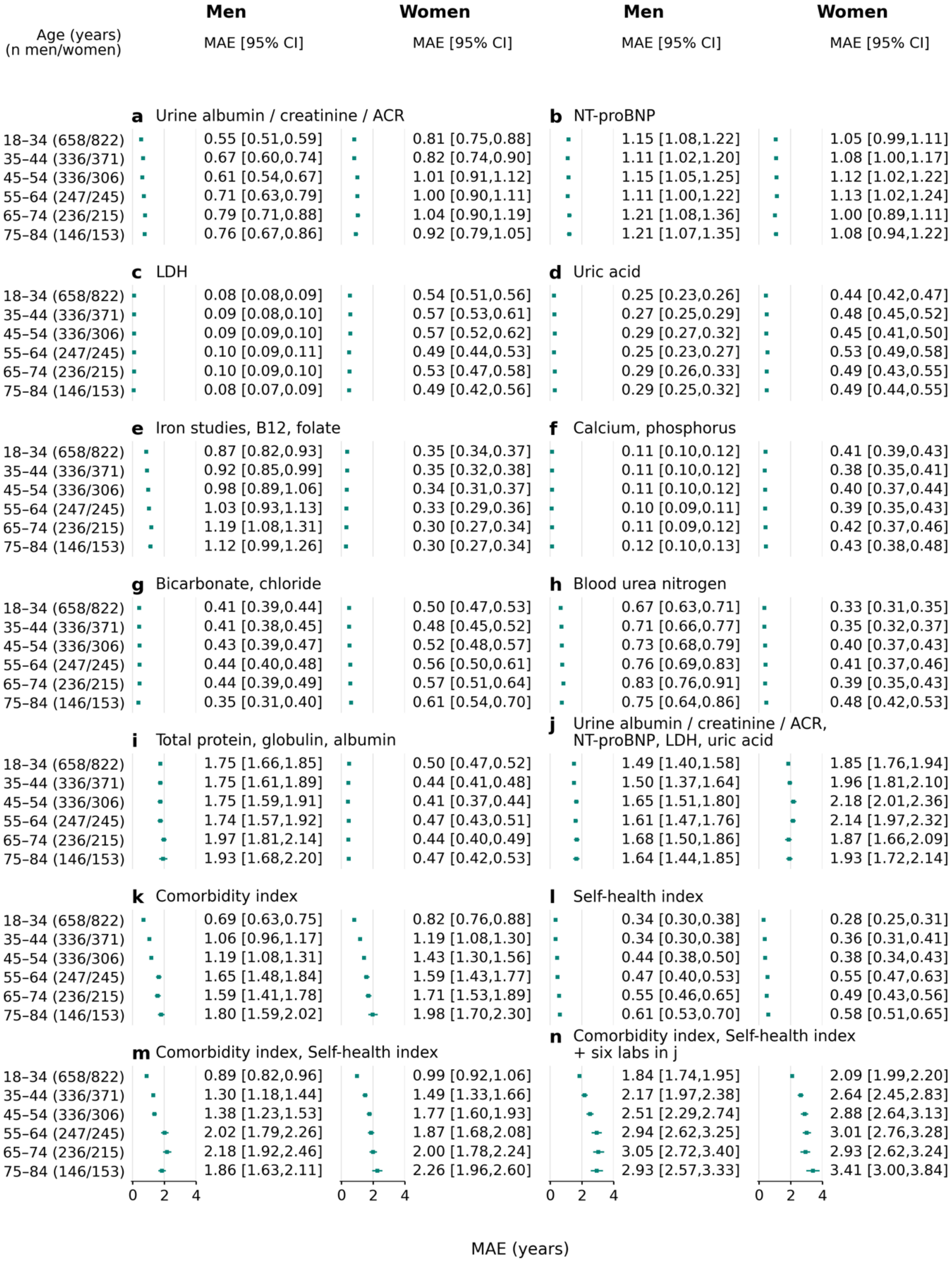


**Supplementary Fig. 1: Stability of LinAge3 estimates after omission of selected inputs in NHANES 2001-2002.** LinAge3 was recalculated using probabilistic principal component analysis in the same 4,071 participants with complete baseline profiles after omission of each indicated biomarker group separately (**a-i**), the six inputs in panels **a-d** together (**j**), the comorbidity index alone (**k**), the self-health index alone (**l**), both the comorbidity and self-health indices (**m**), or both indices together with the six inputs in panel **j** (**n**). In panel **e**, iron studies comprised serum iron, total iron-binding capacity, transferrin saturation and ferritin. Squares show mean absolute error (MAE) relative to each participant’s full-input estimate. Bars show pointwise 95% percentile confidence intervals (CIs) from 10,000 participant bootstrap resamples within each sex and age group. ACR, albumin-to-creatinine ratio; NT-proBNP, N-terminal pro-B-type natriuretic peptide; LDH, lactate dehydrogenase.

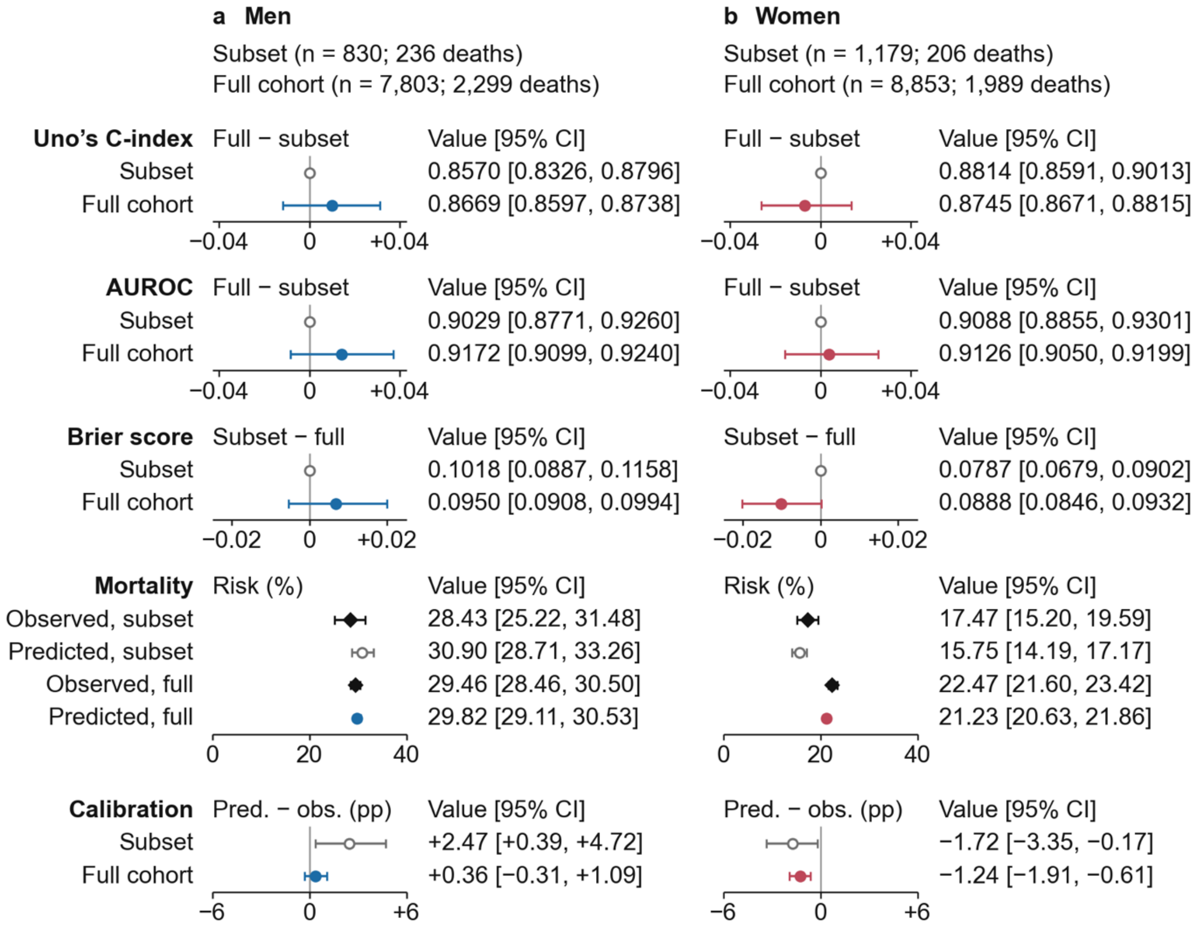


**Supplementary Fig. 2: Mortality prediction by completeness of the baseline profile in NHANES III.** The fixed LinAge3 model was evaluated for 18-year mortality in men (**a**) and women (**b**) aged 18-84 years. The full mortality cohort ($n$ = 16,656) was compared with its near-complete subset ($n$ = 2,009), in which N-terminal pro-B-type natriuretic peptide was the only unavailable input. Both analyses used the same 17-item comorbidity index. Points in the first three rows show performance differences relative to the subset. Positive differences favor the full cohort, indicating a higher Uno’s concordance index (C-index), a higher time-dependent area under the receiver operating characteristic curve (AUROC) or a lower Brier score. Numerical columns show absolute estimates. The mortality row shows observed and mean predicted 18-year mortality (%) in both groups. The calibration row shows mean predicted (pred.) minus observed (obs.) mortality in percentage points (pp), with positive values indicating overprediction and negative values indicating underprediction. Pointwise 95% confidence intervals (CIs) were obtained from 2,000 participant bootstrap resamples within each sex, preserving the overlap between the full cohort and its subset.

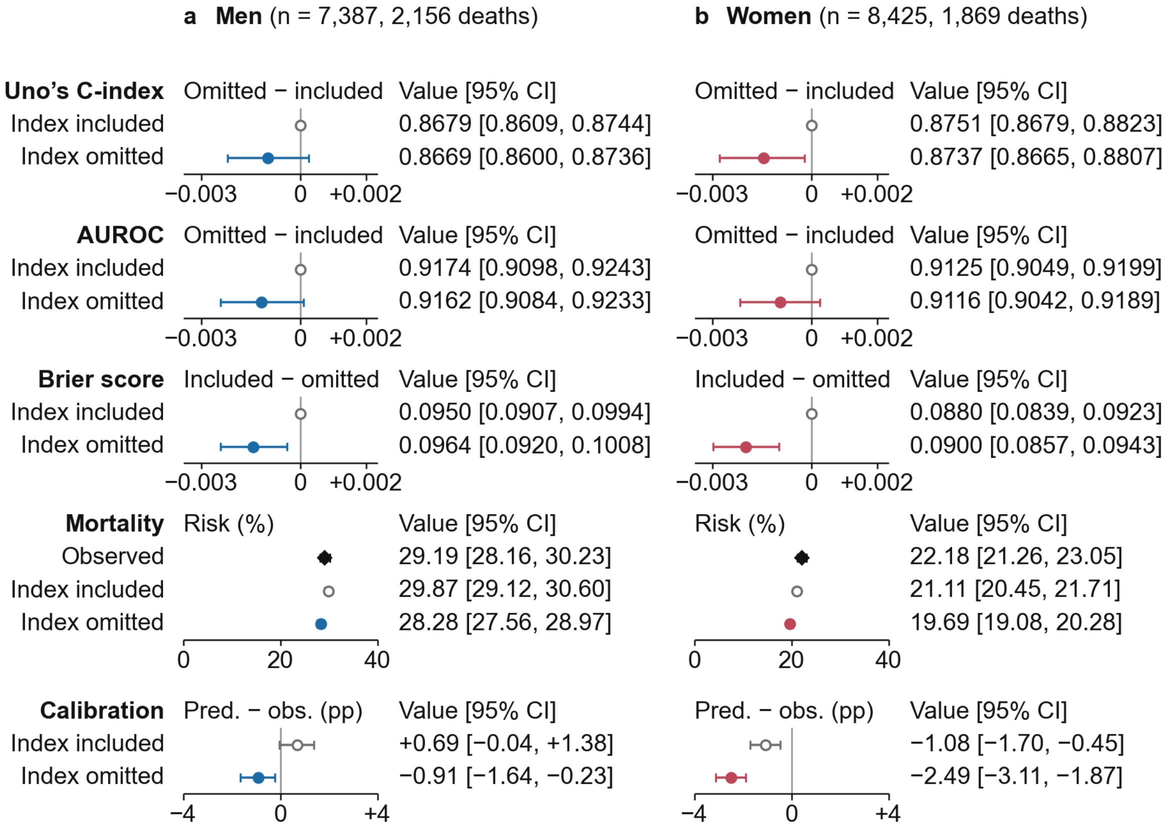


**Supplementary Fig. 3: Mortality prediction after omission of the comorbidity index in NHANES III.** The fixed LinAge3 model was evaluated for 18-year mortality in men (**a**) and women (**b**) aged 18-84 years. Among 15,812 participants whose 17-item comorbidity index was calculated from questionnaire responses, mortality predictions were compared before and after withholding the index. Following omission, component scores and the comorbidity index were estimated from the remaining inputs using probabilistic principal component analysis (PPCA). Estimates of the index were bounded to the range of 0 to 1 before use in the separate comorbidity term of the Cox model. Points in the first three rows show paired performance differences relative to the observed-index analysis. Positive differences favor omission of the comorbidity index, indicating a higher Uno’s concordance index (C-index), a higher time-dependent area under the receiver operating characteristic curve (AUROC) or a lower Brier score after omission. Numerical columns show absolute estimates. The mortality row shows observed 18-year mortality (%) alongside mean predicted mortality with the observed comorbidity index or its PPCA estimate. The calibration row shows mean predicted (pred.) minus observed (obs.) mortality in percentage points (pp), with positive values indicating overprediction and negative values indicating underprediction. Pointwise 95% confidence intervals (CIs) were obtained from 2,000 paired participant bootstrap resamples within each sex.

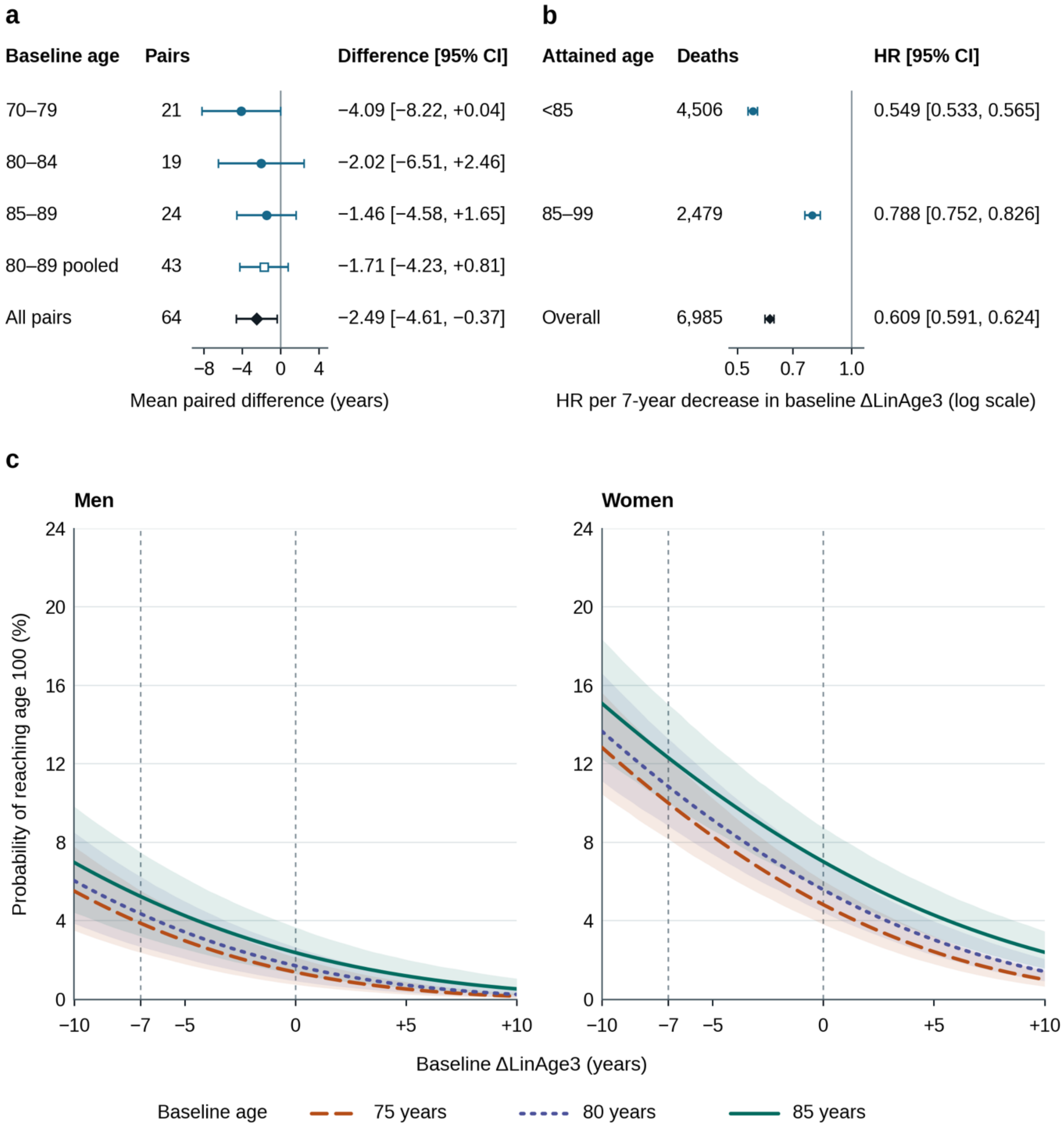


**Supplementary Fig. 4: Sensitivity analysis of baseline ΔLinAge3 and survival to age 100 in NHANES III.** The analyses in Fig. 5 were repeated after excluding participants presumed alive at a calculated age of 100 years or older on December 31, 2019. **a,** Each of the 64 eligible centenarians was rematched by age, sex and survey phase to a peer who died before age 100. Points show mean paired differences in baseline ΔLinAge3, with negative values indicating lower ΔLinAge3 in future centenarians. The open square shows the pooled estimate for baseline ages 80-84 and 85-89 years. Horizontal bars show 95% confidence intervals (CIs) for the mean paired differences. **b,** Points show hazard ratios (HRs) for death from any cause before age 100 per seven-year decrease in baseline ΔLinAge3. HRs were estimated overall and by attained age (age during follow-up) using sex-stratified Cox models in the remaining 17,130 participants aged 18-89 years at examination. Horizontal bars show 95% CIs from 1,000 bootstrap refits. **c,** Curves show the estimated probability of reaching age 100 across baseline ΔLinAge3 values for men (left) and women (right), conditional on survival to the indicated baseline age of 75, 80 or 85 years. Vertical dashed lines mark baseline ΔLinAge3 values of -7 and 0 years. Shading shows pointwise 95% CIs from 2,000 bootstrap refits.

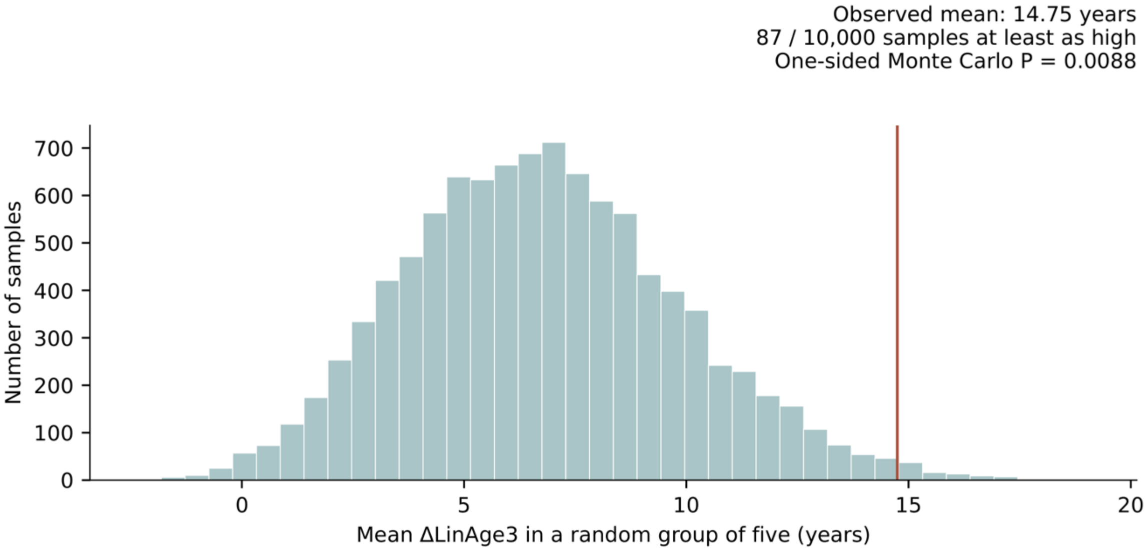


**Supplementary Fig. 5: Mean baseline ΔLinAge3 among participants who subsequently died in CogAge.** The histogram shows mean baseline ΔLinAge3 across 10,000 random groups of five participants drawn uniformly from the full CogAge cohort, without replacement within each group. The red line marks the mean among the five participants who subsequently died.

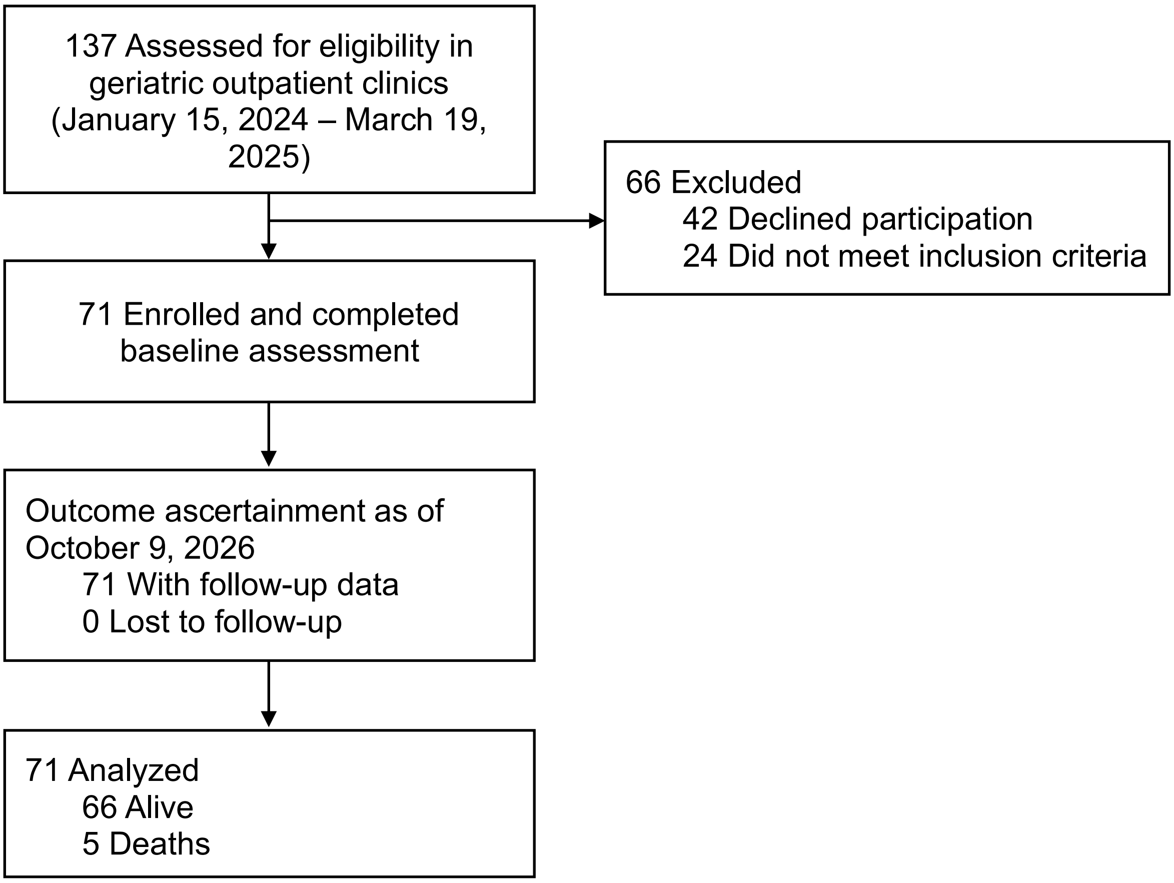


**Supplementary Fig. 6: Participant recruitment and follow-up in CogAge.** The flowchart summarizes outcome ascertainment as of October 9, 2026. Follow-up of the cohort is ongoing.

**Supplementary Table 1. Paired comparisons of mean absolute error in NHANES 2001-2002.**

| Age (years) | *n* | Paired MAE difference (years; 95% CI) | *P* value | Holm-adjusted *P* |
| --- | --- | --- | --- | --- |
| **Men** | | | | |
| 18-34 | 658 | -0.283 (-0.436 to -0.134) | 0.0002 | 0.0015 |
| 35-44 | 336 | -0.257 (-0.481 to -0.037) | 0.0221 | 0.0442 |
| 45-54 | 336 | -0.513 (-0.747 to -0.283) | 1.54E-05 | 0.0001 |
| 55-64 | 247 | -0.783 (-1.089 to -0.480) | 5.82E-07 | 5.24E-06 |
| 65-74 | 236 | -1.221 (-1.589 to -0.866) | 3.75E-11 | 4.12E-10 |
| 75-84 | 146 | -1.405 (-1.798 to -0.991) | 6.11E-12 | 7.33E-11 |
| **Women** | | | | |
| 18-34 | 822 | -0.249 (-0.335 to -0.165) | 6.46E-09 | 7.10E-08 |
| 35-44 | 371 | 0.004 (-0.119 to 0.129) | 0.9458 | 1.0000 |
| 45-54 | 306 | 0.188 (0.020 to 0.356) | 0.0278 | 0.1668 |
| 55-64 | 245 | -0.054 (-0.336 to 0.221) | 0.7054 | 1.0000 |
| 65-74 | 215 | -0.903 (-1.267 to -0.546) | 9.49E-07 | 8.54E-06 |
| 75-84 | 153 | -2.480 (-2.968 to -1.994) | 1.77E-23 | 2.13E-22 |

Following omission of 20 selected inputs, paired mean absolute error (MAE) differences were calculated as probabilistic principal component analysis (PPCA) minus training-mean imputation relative to full-input LinAge3 estimates. Negative values favor PPCA. Confidence intervals (CIs) are pointwise 95% paired-bootstrap intervals. *P* values are from two-sided approximate Wald tests using paired-bootstrap standard errors. Holm adjustment covered 12 comparisons per sex across Supplementary Tables 1 and 2.

**Supplementary Table 2. Paired comparisons of the percentage of participants with absolute errors of at least seven years in NHANES 2001-2002.**

| Age (years) | *n* | Difference in percentage (percentage points; 95% CI) | *P* value | Holm-adjusted *P* |
| --- | --- | --- | --- | --- |
| **Men** | | | | |
| 18-34 | 658 | -2.584 (-4.255 to -0.912) | 0.0033 | 0.0103 |
| 35-44 | 336 | 0.000 (-1.488 to 1.786) | 1.0000 | 1.0000 |
| 45-54 | 336 | -4.167 (-6.845 to -1.786) | 0.0026 | 0.0103 |
| 55-64 | 247 | -7.692 (-11.741 to -3.644) | 0.0003 | 0.0016 |
| 65-74 | 236 | -13.983 (-19.068 to -9.322) | 3.61E-08 | 3.61E-07 |
| 75-84 | 146 | -14.384 (-21.233 to -8.219) | 4.92E-05 | 0.0003 |
| **Women** | | | | |
| 18-34 | 822 | -0.365 (-0.973 to 0.243) | 0.4531 | 1.0000 |
| 35-44 | 371 | 0.539 (-0.539 to 1.617) | 0.6250 | 1.0000 |
| 45-54 | 306 | -0.654 (-2.288 to 0.980) | 0.6875 | 1.0000 |
| 55-64 | 245 | -3.265 (-6.122 to -0.816) | 0.0215 | 0.1504 |
| 65-74 | 215 | -5.581 (-9.302 to -2.326) | 0.0018 | 0.0146 |
| 75-84 | 153 | -16.993 (-23.529 to -11.111) | 2.16E-07 | 2.16E-06 |

Following omission of 20 selected inputs, paired differences were calculated as probabilistic principal component analysis (PPCA) minus training-mean imputation in percentage points. Negative values favor PPCA. Absolute errors were measured relative to full-input LinAge3 estimates, with the seven-year threshold applied before rounding. Confidence intervals (CIs) are pointwise 95% paired-bootstrap intervals. *P* values are from exact two-sided McNemar tests. Holm adjustment covered 12 comparisons per sex across Supplementary Tables 1 and 2.

**Supplementary Table 3. Mortality prediction relative to chronological age in NHANES 2001-2002.**

| Measure | Metric | Estimate (95% CI) | Difference versus age (95% CI) | *P* value | Holm-adjusted *P* |
|---|---|---|---|---|---|
| **Men, 18-84 years** | | | | | |
| Chronological age | Uno’s C-index | 0.8291 (0.8110 to 0.8466) | 0 (reference) | — | — |
| | AUROC | 0.8669 (0.8459 to 0.8878) | 0 (reference) | — | — |
| | Brier score | 0.1121 (0.1020 to 0.1224) | 0 (reference) | — | — |
| Comorbidity index | Uno’s C-index | 0.7040 (0.6785 to 0.7276) | -0.1252 (-0.1508 to -0.1014) | 7.312E-23 | 2.413E-21 |
| | AUROC | 0.7359 (0.7062 to 0.7650) | -0.1310 (-0.1621 to -0.1027) | 1.844E-18 | 5.9E-17 |
| | Brier score | 0.1523 (0.1425 to 0.1625) | -0.0402 (-0.0510 to -0.0295) | 1.165E-13 | 3.612E-12 |
| LinAge3 | Uno’s C-index | 0.8572 (0.8397 to 0.8727) | 0.0280 (0.0199 to 0.0361) | 3.139E-11 | 9.104E-10 |
| | AUROC | 0.8927 (0.8724 to 0.9114) | 0.0258 (0.0161 to 0.0359) | 6.069E-07 | 1.55E-05 |
| | Brier score | 0.1006 (0.0906 to 0.1112) | 0.0115 (0.0056 to 0.0173) | 1.435E-04 | 0.00244 |
| Comorb omitted | Uno’s C-index | 0.8574 (0.8397 to 0.8729) | 0.0282 (0.0200 to 0.0362) | 1.376E-11 | 4.128E-10 |
| | AUROC | 0.8922 (0.8718 to 0.9105) | 0.0252 (0.0154 to 0.0355) | 8.818E-07 | 2.089E-05 |
| | Brier score | 0.1009 (0.0910 to 0.1112) | 0.0112 (0.0052 to 0.0168) | 2.135E-04 | 0.003202 |
| 6 labs omitted | Uno’s C-index | 0.8548 (0.8373 to 0.8703) | 0.0257 (0.0174 to 0.0336) | 1.066E-09 | 2.984E-08 |
| | AUROC | 0.8915 (0.8712 to 0.9106) | 0.0246 (0.0150 to 0.0348) | 2.125E-06 | 4.675E-05 |
| | Brier score | 0.1019 (0.0920 to 0.1122) | 0.0102 (0.0042 to 0.0162) | 8.735E-04 | 0.007861 |
| 20 labs omitted | Uno’s C-index | 0.8531 (0.8357 to 0.8692) | 0.0239 (0.0159 to 0.0318) | 5.895E-09 | 1.592E-07 |
| | AUROC | 0.8894 (0.8695 to 0.9089) | 0.0225 (0.0125 to 0.0326) | 5.961E-06 | 1.192E-04 |
| | Brier score | 0.1021 (0.0922 to 0.1123) | 0.0100 (0.0043 to 0.0159) | 6.097E-04 | 0.007317 |
| **Women, 18-84 years** | | | | | |
| Chronological age | Uno’s C-index | 0.8732 (0.8559 to 0.8884) | 0 (reference) | — | — |
| | AUROC | 0.9059 (0.8863 to 0.9228) | 0 (reference) | — | — |
| | Brier score | 0.0791 (0.0706 to 0.0885) | 0 (reference) | — | — |
| Comorbidity index | Uno’s C-index | 0.7574 (0.7324 to 0.7806) | -0.1159 (-0.1409 to -0.0912) | 1.825E-19 | 6.022E-18 |
| | AUROC | 0.7739 (0.7440 to 0.8015) | -0.1320 (-0.1622 to -0.1040) | 5.213E-19 | 1.668E-17 |
| | Brier score | 0.1176 (0.1074 to 0.1280) | -0.0385 (-0.0480 to -0.0288) | 1.043E-14 | 3.232E-13 |
| LinAge3 | Uno’s C-index | 0.8908 (0.8740 to 0.9057) | 0.0176 (0.0110 to 0.0245) | 2.471E-07 | 7.414E-06 |
| | AUROC | 0.9186 (0.9006 to 0.9348) | 0.0127 (0.0057 to 0.0204) | 6.406E-04 | 0.01089 |
| | Brier score | 0.0710 (0.0626 to 0.0795) | 0.0082 (0.0043 to 0.0123) | 4.465E-05 | 0.001072 |

**Supplementary Table 3. Mortality prediction relative to chronological age in NHANES 2001-2002.**

| Measure | Metric | Estimate (95% CI) | Difference versus age (95% CI) | *P* value | Holm-adjusted *P* |
| --- | --- | --- | --- | --- | --- |
| Comorb omitted | Uno’s C-index | 0.8897 (0.8732 to 0.9047) | 0.0164 (0.0100 to 0.0230) | 5.113E-07 | 1.483E-05 |
| | AUROC | 0.9175 (0.8991 to 0.9340) | 0.0116 (0.0049 to 0.0188) | 0.0011 | 0.0176 |
| | Brier score | 0.0713 (0.0629 to 0.0801) | 0.0078 (0.0040 to 0.0118) | 8.292E-05 | 0.001907 |
| 6 labs omitted | Uno’s C-index | 0.8870 (0.8698 to 0.9021) | 0.0138 (0.0076 to 0.0202) | 1.798E-05 | 4.496E-04 |
| | AUROC | 0.9161 (0.8978 to 0.9323) | 0.0101 (0.0033 to 0.0176) | 0.004092 | 0.05729 |
| | Brier score | 0.0737 (0.0651 to 0.0825) | 0.0055 (0.0018 to 0.0095) | 0.005187 | 0.06224 |
| 20 labs omitted | Uno’s C-index | 0.8858 (0.8684 to 0.9011) | 0.0125 (0.0064 to 0.0190) | 9.656E-05 | 0.002079 |
| | AUROC | 0.9154 (0.8972 to 0.9320) | 0.0095 (0.0029 to 0.0169) | 0.006662 | 0.07328 |
| | Brier score | 0.0744 (0.0658 to 0.0833) | 0.0048 (0.0010 to 0.0088) | 0.01478 | 0.1478 |
| **Men, 65-84 years** | | | | | |
| Chronological age | Uno’s C-index | 0.6644 (0.6308 to 0.6996) | 0 (reference) | — | — |
| | AUROC | 0.8066 (0.7511 to 0.8565) | 0 (reference) | — | — |
| | Brier score | 0.1789 (0.1576 to 0.1997) | 0 (reference) | — | — |
| Comorbidity index | Uno’s C-index | 0.5633 (0.5296 to 0.5985) | -0.1011 (-0.1510 to -0.0506) | 6.077E-05 | 0.001094 |
| | AUROC | 0.6058 (0.5351 to 0.6772) | -0.2008 (-0.2829 to -0.1175) | 3E-06 | 6.301E-05 |
| | Brier score | 0.2080 (0.1836 to 0.2319) | -0.0291 (-0.0403 to -0.0180) | 5.961E-07 | 1.55E-05 |
| LinAge3 | Uno’s C-index | 0.7261 (0.6970 to 0.7538) | 0.0617 (0.0286 to 0.0941) | 2.836E-04 | 0.003781 |
| | AUROC | 0.8421 (0.7936 to 0.8884) | 0.0355 (-0.0199 to 0.0911) | 0.2142 | 0.8552 |
| | Brier score | 0.1513 (0.1296 to 0.1730) | 0.0276 (0.0112 to 0.0440) | 7.241E-04 | 0.007561 |
| Comorb omitted | Uno’s C-index | 0.7274 (0.6979 to 0.7558) | 0.0630 (0.0303 to 0.0955) | 1.7E-04 | 0.002719 |
| | AUROC | 0.8428 (0.7917 to 0.8887) | 0.0362 (-0.0214 to 0.0921) | 0.2138 | 0.8552 |
| | Brier score | 0.1508 (0.1287 to 0.1718) | 0.0281 (0.0114 to 0.0442) | 6.874E-04 | 0.007561 |
| 6 labs omitted | Uno’s C-index | 0.7147 (0.6848 to 0.7431) | 0.0503 (0.0159 to 0.0837) | 0.003432 | 0.02746 |
| | AUROC | 0.8339 (0.7812 to 0.8806) | 0.0273 (-0.0336 to 0.0856) | 0.3725 | 0.8552 |
| | Brier score | 0.1536 (0.1313 to 0.1757) | 0.0253 (0.0077 to 0.0425) | 0.003436 | 0.02746 |
| 20 labs omitted | Uno’s C-index | 0.7082 (0.6773 to 0.7377) | 0.0438 (0.0100 to 0.0780) | 0.01218 | 0.0609 |
| | AUROC | 0.8224 (0.7680 to 0.8733) | 0.0158 (-0.0443 to 0.0760) | 0.6101 | 0.8552 |
| | Brier score | 0.1547 (0.1340 to 0.1761) | 0.0241 (0.0070 to 0.0416) | 0.006775 | 0.04065 |

**Supplementary Table 3. Mortality prediction relative to chronological age in NHANES 2001-2002.**

| Measure | Metric | Estimate (95% CI) | Difference versus age (95% CI) | *P* value | Holm-adjusted *P* |
|---|---|---|---|---|---|
| NHANES-derived CFS | Uno’s C-index | 0.5844 (0.5513 to 0.6164) | -0.0800 (-0.1237 to -0.0368) | 2.7E-04 | 0.003781 |
| | AUROC | 0.6347 (0.5629 to 0.7034) | -0.1719 (-0.2529 to -0.0943) | 1.524E-05 | 2.896E-04 |
| | Brier score | 0.2049 (0.1804 to 0.2286) | -0.0260 (-0.0365 to -0.0155) | 8.703E-07 | 2.089E-05 |
| **Women, 65-84 years** | | | | | |
| Chronological age | Uno’s C-index | 0.6883 (0.6536 to 0.7205) | 0 (reference) | — | — |
| | AUROC | 0.7618 (0.6978 to 0.8203) | 0 (reference) | — | — |
| | Brier score | 0.1919 (0.1698 to 0.2166) | 0 (reference) | — | — |
| Comorbidity index | Uno’s C-index | 0.5926 (0.5541 to 0.6297) | -0.0957 (-0.1440 to -0.0478) | 1.238E-04 | 0.002351 |
| | AUROC | 0.5729 (0.4945 to 0.6499) | -0.1889 (-0.2820 to -0.0944) | 9.449E-05 | 0.002079 |
| | Brier score | 0.2338 (0.2142 to 0.2539) | -0.0419 (-0.0657 to -0.0184) | 5.347E-04 | 0.009625 |
| LinAge3 | Uno’s C-index | 0.7490 (0.7181 to 0.7796) | 0.0607 (0.0345 to 0.0887) | 1.372E-05 | 3.567E-04 |
| | AUROC | 0.8049 (0.7450 to 0.8557) | 0.0431 (-0.0035 to 0.0904) | 0.06696 | 0.3348 |
| | Brier score | 0.1740 (0.1520 to 0.1992) | 0.0179 (0.0009 to 0.0350) | 0.0417 | 0.2567 |
| Comorb omitted | Uno’s C-index | 0.7487 (0.7190 to 0.7790) | 0.0604 (0.0355 to 0.0869) | 7.701E-06 | 2.079E-04 |
| | AUROC | 0.8088 (0.7522 to 0.8589) | 0.0470 (0.0039 to 0.0917) | 0.03667 | 0.2567 |
| | Brier score | 0.1725 (0.1503 to 0.1973) | 0.0194 (0.0027 to 0.0363) | 0.02387 | 0.1939 |
| 6 labs omitted | Uno’s C-index | 0.7268 (0.6946 to 0.7584) | 0.0385 (0.0129 to 0.0668) | 0.004412 | 0.05736 |
| | AUROC | 0.7798 (0.7157 to 0.8364) | 0.0179 (-0.0279 to 0.0663) | 0.4525 | 1.000 |
| | Brier score | 0.1861 (0.1610 to 0.2145) | 0.0058 (-0.0113 to 0.0228) | 0.5083 | 1.000 |
| 20 labs omitted | Uno’s C-index | 0.7197 (0.6876 to 0.7520) | 0.0314 (0.0052 to 0.0593) | 0.02155 | 0.1939 |
| | AUROC | 0.7700 (0.7017 to 0.8302) | 0.0082 (-0.0396 to 0.0553) | 0.7338 | 1.000 |
| | Brier score | 0.1892 (0.1645 to 0.2180) | 0.0027 (-0.0150 to 0.0206) | 0.7685 | 1.000 |
| NHANES-derived CFS | Uno’s C-index | 0.5697 (0.5362 to 0.6027) | -0.1186 (-0.1655 to -0.0696) | 1.042E-06 | 2.918E-05 |
| | AUROC | 0.5711 (0.5051 to 0.6383) | -0.1907 (-0.2864 to -0.0941) | 1.023E-04 | 0.002079 |
| | Brier score | 0.2327 (0.2136 to 0.2509) | -0.0408 (-0.0652 to -0.0155) | 0.001518 | 0.02277 |

Differences are the listed measure minus chronological age for concordance index (C-index) and time-dependent area under the receiver operating characteristic curve (AUROC), and chronological age minus the listed measure for Brier score. Positive values favor the listed measure. Confidence intervals (CIs) are pointwise 95% intervals. *P* values compare each measure with chronological age, with Holm adjustment across 33 comparisons per sex within this table. “Comorb omitted” denotes omission of the observed comorbidity index and its reconstruction using probabilistic principal component analysis. Laboratory omission conditions are defined in Fig. 2. CFS, Clinical Frailty Scale.

**Supplementary Table 4. Changes in mortality prediction after biomarker omission in NHANES 2001-2002.**

| Condition | Metric | Difference versus full-input LinAge3 (95% CI) | *P* value | Holm-adjusted *P* |
|---|---|---|---|---|
| **Men, 18-84 years** | | | | |
| 6 labs omitted | Uno’s C-index | -0.0024 (-0.0044 to -0.0003) | 0.02247 | 0.2247 |
| | AUROC | -0.0012 (-0.0038 to 0.0013) | 0.3475 | 1.000 |
| | Brier score | -0.0013 (-0.0030 to 0.0004) | 0.1358 | 0.9948 |
| 20 labs omitted | Uno’s C-index | -0.0041 (-0.0076 to -0.0002) | 0.02593 | 0.2334 |
| | AUROC | -0.0034 (-0.0075 to 0.0010) | 0.1244 | 0.9948 |
| | Brier score | -0.0015 (-0.0041 to 0.0013) | 0.2783 | 1.000 |
| **Women, 18-84 years** | | | | |
| 6 labs omitted | Uno’s C-index | -0.0038 (-0.0061 to -0.0017) | 6.099E-04 | 0.00488 |
| | AUROC | -0.0026 (-0.0050 to -0.0002) | 0.04163 | 0.07367 |
| | Brier score | -0.0027 (-0.0045 to -0.0009) | 0.00287 | 0.01722 |
| 20 labs omitted | Uno’s C-index | -0.0050 (-0.0077 to -0.0025) | 1.943E-04 | 0.001943 |
| | AUROC | -0.0032 (-0.0063 to -0.0003) | 0.03683 | 0.07367 |
| | Brier score | -0.0034 (-0.0054 to -0.0015) | 5.193E-04 | 0.004673 |
| **Men, 65-84 years** | | | | |
| 6 labs omitted | Uno’s C-index | -0.0114 (-0.0207 to -0.0026) | 0.01057 | 0.1268 |
| | AUROC | -0.0082 (-0.0256 to 0.0083) | 0.3454 | 1.000 |
| | Brier score | -0.0023 (-0.0078 to 0.0030) | 0.4041 | 1.000 |
| 20 labs omitted | Uno’s C-index | -0.0179 (-0.0319 to -0.0036) | 0.01195 | 0.1314 |
| | AUROC | -0.0196 (-0.0453 to 0.0062) | 0.133 | 0.9948 |
| | Brier score | -0.0035 (-0.0118 to 0.0051) | 0.417 | 1.000 |
| **Women, 65-84 years** | | | | |
| 6 labs omitted | Uno’s C-index | -0.0222 (-0.0324 to -0.0119) | 2.485E-05 | 2.734E-04 |
| | AUROC | -0.0251 (-0.0436 to -0.0059) | 0.01039 | 0.03118 |
| | Brier score | -0.0120 (-0.0201 to -0.0039) | 0.003516 | 0.01758 |
| 20 labs omitted | Uno’s C-index | -0.0293 (-0.0416 to -0.0178) | 1.536E-06 | 1.843E-05 |
| | AUROC | -0.0349 (-0.0582 to -0.0126) | 0.004101 | 0.01758 |
| | Brier score | -0.0152 (-0.0240 to -0.0061) | 0.001186 | 0.008301 |

Differences are incomplete-profile minus full-input LinAge3 for concordance index (C-index) and time-dependent area under the receiver operating characteristic curve (AUROC), with the direction reversed for Brier score. Negative values indicate poorer performance after omission. Confidence intervals (CIs) are pointwise 95% intervals. *P* values compare each omission condition with full-input LinAge3, with Holm adjustment across 12 comparisons per sex within this table. The six and 20 omitted laboratory inputs are shown in Supplementary Fig. 1j and Supplementary Fig. 1a-i, respectively.

**Supplementary Table 5. Calibration of 18-year mortality predictions by sex and age group in NHANES 2001-2002.**

| Age (years) | *n* / deaths | Observed mortality (%) | Condition | Predicted mortality (%) | Calibration gap (percentage points, 95% CI) |
| --- | --- | --- | --- | --- | --- |
| **Men** | | | | | |
| All ages | 1,959 / 451 | 23.20 | LinAge3 | 25.54 | 2.33 (0.95 to 3.72) |
| | | | Comorb omitted | 25.28 | 2.08 (0.71 to 3.46) |
| | | | 6 labs omitted | 26.25 | 3.05 (1.64 to 4.43) |
| | | | 20 labs omitted | 24.66 | 1.45 (0.03 to 2.85) |
| 18-34 | 658 / 22 | 3.40 | LinAge3 | 3.01 | -0.39 (-1.85 to 0.91) |
| | | | Comorb omitted | 3.02 | -0.38 (-1.83 to 0.93) |
| | | | 6 labs omitted | 3.23 | -0.17 (-1.62 to 1.14) |
| | | | 20 labs omitted | 2.91 | -0.49 (-1.95 to 0.83) |
| 35-44 | 336 / 29 | 8.83 | LinAge3 | 9.29 | 0.46 (-2.48 to 3.18) |
| | | | Comorb omitted | 9.18 | 0.36 (-2.62 to 3.06) |
| | | | 6 labs omitted | 9.94 | 1.11 (-1.84 to 3.84) |
| | | | 20 labs omitted | 8.99 | 0.16 (-2.80 to 2.92) |
| 45-54 | 336 / 52 | 15.58 | LinAge3 | 19.44 | 3.86 (-0.0046 to 7.37) |
| | | | Comorb omitted | 19.23 | 3.65 (-0.20 to 7.13) |
| | | | 6 labs omitted | 20.74 | 5.16 (1.31 to 8.58) |
| | | | 20 labs omitted | 18.71 | 3.13 (-0.72 to 6.57) |
| 55-64 | 247 / 83 | 34.03 | LinAge3 | 40.53 | 6.50 (0.93 to 12.00) |
| | | | Comorb omitted | 39.72 | 5.69 (0.04 to 11.18) |
| | | | 6 labs omitted | 42.49 | 8.45 (2.79 to 14.04) |
| | | | 20 labs omitted | 39.38 | 5.35 (-0.30 to 10.86) |
| 65-74 | 236 / 128 | 54.51 | LinAge3 | 66.53 | 12.02 (6.00 to 17.54) |
| | | | Comorb omitted | 65.96 | 11.45 (5.48 to 17.04) |
| | | | 6 labs omitted | 67.03 | 12.52 (6.51 to 18.08) |
| | | | 20 labs omitted | 63.54 | 9.03 (3.03 to 14.69) |
| 75-84 | 146 / 137 | 93.97 | LinAge3 | 86.86 | -7.11 (-10.95 to -2.96) |
| | | | Comorb omitted | 86.40 | -7.57 (-11.40 to -3.51) |
| | | | 6 labs omitted | 86.85 | -7.12 (-10.99 to -3.00) |
| | | | 20 labs omitted | 84.64 | -9.33 (-13.28 to -5.23) |
| **Women** | | | | | |
| All ages | 2,112 / 341 | 16.38 | LinAge3 | 16.35 | -0.03 (-1.22 to 1.10) |
| | | | Comorb omitted | 16.03 | -0.35 (-1.54 to 0.80) |
| | | | 6 labs omitted | 17.42 | 1.04 (-0.19 to 2.19) |
| | | | 20 labs omitted | 16.93 | 0.54 (-0.69 to 1.73) |
| 18-34 | 822 / 9 | 1.10 | LinAge3 | 0.92 | -0.18 (-0.97 to 0.52) |
| | | | Comorb omitted | 0.90 | -0.20 (-0.98 to 0.50) |
| | | | 6 labs omitted | 1.06 | -0.05 (-0.83 to 0.64) |
| | | | 20 labs omitted | 1.03 | -0.07 (-0.85 to 0.62) |
| 35-44 | 371 / 20 | 5.39 | LinAge3 | 3.45 | -1.94 (-4.23 to 0.11) |
| | | | Comorb omitted | 3.35 | -2.04 (-4.37 to 0.02) |
| | | | 6 labs omitted | 3.92 | -1.47 (-3.78 to 0.56) |
| | | | 20 labs omitted | 3.86 | -1.53 (-3.84 to 0.50) |
| 45-54 | 306 / 27 | 9.01 | LinAge3 | 9.87 | 0.86 (-2.28 to 3.64) |
| | | | Comorb omitted | 9.54 | 0.54 (-2.58 to 3.35) |
| | | | 6 labs omitted | 11.03 | 2.02 (-1.20 to 4.79) |
| | | | 20 labs omitted | 10.59 | 1.59 (-1.68 to 4.42) |
| 55-64 | 245 / 60 | 24.96 | LinAge3 | 26.21 | 1.25 (-3.99 to 6.30) |
| | | | Comorb omitted | 25.53 | 0.57 (-4.54 to 5.78) |
| | | | 6 labs omitted | 28.94 | 3.98 (-1.29 to 9.10) |
| | | | 20 labs omitted | 27.87 | 2.91 (-2.37 to 8.07) |
| 65-74 | 215 / 96 | 45.30 | LinAge3 | 48.34 | 3.04 (-3.09 to 9.23) |
| | | | Comorb omitted | 47.33 | 2.02 (-4.15 to 8.14) |
| | | | 6 labs omitted | 51.26 | 5.96 (-0.42 to 12.42) |

**Supplementary Table 5. Calibration of 18-year mortality predictions by sex and age group in NHANES 2001-2002.**

| Age (years) | *n* / deaths | Observed mortality (%) | Condition | Predicted mortality (%) | Calibration gap (percentage points, 95% CI) |
|---|---|---|---|---|---|
| | | | 20 labs omitted | 50.02 | 4.71 (-1.55 to 11.03) |
| 75-84 | 153 / 129 | 85.70 | LinAge3 | 82.71 | -2.99 (-8.48 to 2.72) |
| | | | Comorb omitted | 81.81 | -3.89 (-9.44 to 1.83) |
| | | | 6 labs omitted | 84.85 | -0.85 (-6.49 to 5.24) |
| | | | 20 labs omitted | 82.64 | -3.07 (-8.76 to 3.09) |

Observed mortality was estimated as one minus Kaplan-Meier survival at 18 years. The calibration gap was calculated as mean predicted mortality minus observed mortality and expressed in percentage points. Positive values indicate overprediction and negative values indicate underprediction. Pointwise 95% confidence intervals (CIs) were obtained from 2,000 paired bootstrap resamples of participants within each sex. “Comorb omitted” denotes omission of the observed comorbidity index and its reconstruction using probabilistic principal component analysis.

**Supplementary Table 6. Survival comparisons between low and high baseline score groups in NHANES 2001-2002.**

| Age (years) | Measure | Low cutoff (Q25) | High cutoff (Q75) | *P* value | Holm-adjusted *P* |
|---|---|---|---|---|---|
| **Men** | | | | | |
| 18-34 | ΔLinAge3 | -2.220 | 4.209 | 0.5815 | 1.0000 |
| | Comorbidity index | 0.000 | 0.045 | 0.6171 | 1.0000 |
| 35-44 | ΔLinAge3 | -4.462 | 3.477 | 1.15E-05 | 1.27E-04 |
| | Comorbidity index | 0.000 | 0.091 | 0.0013 | 0.0121 |
| 45-54 | ΔLinAge3 | -5.815 | 4.326 | 1.02E-05 | 1.23E-04 |
| | Comorbidity index | 0.000 | 0.091 | 0.0281 | 0.1405 |
| 55-64 | ΔLinAge3 | -5.208 | 5.543 | 7.73E-07 | 1.00E-05 |
| | Comorbidity index | 0.045 | 0.136 | 0.0586 | 0.2342 |
| 65-74 | ΔLinAge3 | -3.641 | 6.113 | 7.78E-10 | 1.09E-08 |
| | Comorbidity index | 0.045 | 0.182 | 0.0027 | 0.0216 |
| | NHANES-derived CFS | 2 | 4 | 0.0154 | 0.1077 |
| 75-84 | ΔLinAge3 | -3.722 | 5.479 | 0.0009 | 0.0086 |
| | Comorbidity index | 0.045 | 0.182 | 0.3875 | 1.0000 |
| | NHANES-derived CFS | 3 | 4 | 0.0206 | 0.1236 |
| **Women** | | | | | |
| 18-34 | ΔLinAge3 | -3.115 | 1.732 | 0.3137 | 0.9410 |
| | Comorbidity index | 0.000 | 0.045 | 0.3818 | 0.9410 |
| 35-44 | ΔLinAge3 | -5.459 | 0.605 | 0.1858 | 0.7431 |
| | Comorbidity index | 0.000 | 0.091 | 0.3654 | 0.9410 |
| 45-54 | ΔLinAge3 | -5.816 | 1.194 | 0.0005 | 0.0050 |
| | Comorbidity index | 0.045 | 0.136 | 0.0069 | 0.0552 |
| 55-64 | ΔLinAge3 | -5.113 | 2.675 | 5.10E-06 | 6.63E-05 |
| | Comorbidity index | 0.045 | 0.182 | 0.0040 | 0.0364 |
| 65-74 | ΔLinAge3 | -4.862 | 2.327 | 2.90E-05 | 3.49E-04 |
| | Comorbidity index | 0.091 | 0.182 | 0.0720 | 0.3601 |
| | NHANES-derived CFS | 3 | 4 | 0.0084 | 0.0587 |
| 75-84 | ΔLinAge3 | -2.959 | 4.941 | 2.06E-06 | 2.88E-05 |
| | Comorbidity index | 0.091 | 0.227 | 0.0088 | 0.0587 |
| | NHANES-derived CFS | 3 | 4 | 0.0002 | 0.0019 |

Log-rank tests compared low (≤ Q25) and high (≥ Q75) groups within each measure over 18 years. Q25 and Q75 denote the 25th and 75th percentiles within each sex, age group and analysis cohort, including ties. ΔLinAge3 cutoffs are in years. Holm adjustment covered 14 comparisons per sex across all six age groups. CFS, Clinical Frailty Scale.

**Supplementary Table 7. Survival estimates by baseline score and age group in NHANES 2001-2002.**

| | | Low group | | High group | |
|---|---|---|---|---|---|
| **Age (years)** | **Measure** | ***n* / deaths** | **18-year survival % (95% CI)** | ***n* / deaths** | **18-year survival % (95% CI)** |
| **Men** | | | | | |
| 18-34 | ΔLinAge3 | 165 / 6 | 96.4 (92.1-98.3) | 165 / 8 | 95.2 (90.5-97.5) |
| | Comorbidity index | 446 / 16 | 96.3 (94.1-97.7) | 212 / 6 | 97.2 (93.8-98.7) |
| 35-44 | ΔLinAge3 | 84 / 1 | 98.8 (91.8-99.8) | 84 / 20 | 75.6 (64.7-83.6) |
| | Comorbidity index | 145 / 8 | 94.5 (89.3-97.2) | 91 / 17 | 80.6 (70.5-87.6) |
| 45-54 | ΔLinAge3 | 84 / 6 | 92.9 (84.8-96.7) | 84 / 29 | 65.0 (53.6-74.3) |
| | Comorbidity index | 114 / 12 | 89.5 (82.2-93.9) | 124 / 26 | 78.6 (70.1-84.9) |
| 55-64 | ΔLinAge3 | 62 / 11 | 82.3 (70.3-89.8) | 62 / 37 | 39.1 (26.7-51.4) |
| | Comorbidity index | 104 / 30 | 71.0 (61.1-78.7) | 86 / 36 | 57.0 (45.5-67.0) |
| 65-74 | ΔLinAge3 | 59 / 21 | 64.4 (50.8-75.1) | 59 / 49 | 16.9 (8.7-27.5) |
| | Comorbidity index | 82 / 40 | 50.7 (39.4-61.1) | 66 / 45 | 31.8 (21.0-43.1) |
| | NHANES-derived CFS | 73 / 32 | 56.2 (44.1-66.6) | 119 / 72 | 39.4 (30.7-48.1) |
| 75-84 | ΔLinAge3 | 36 / 33 | 8.3 (2.1-20.1) | 36 / 36 | 0.0 |
| | Comorbidity index | 40 / 38 | 5.0 (0.9-14.8) | 53 / 49 | 7.5 (2.4-16.6) |
| | NHANES-derived CFS | 43 / 38 | 10.9 (3.7-22.5) | 100 / 96 | 4.0 (1.3-9.2) |
| **Women** | | | | | |
| 18-34 | ΔLinAge3 | 206 / 3 | 98.5 (95.6-99.5) | 206 / 1 | 99.5 (96.4-99.9) |
| | Comorbidity index | 482 / 4 | 99.2 (97.8-99.7) | 340 / 5 | 98.5 (96.4-99.4) |
| 35-44 | ΔLinAge3 | 93 / 3 | 96.8 (90.3-98.9) | 93 / 7 | 92.5 (84.9-96.3) |
| | Comorbidity index | 138 / 6 | 95.7 (90.6-98.0) | 116 / 8 | 93.1 (86.7-96.5) |
| 45-54 | ΔLinAge3 | 77 / 2 | 97.4 (90.0-99.3) | 77 / 16 | 78.5 (67.3-86.3) |
| | Comorbidity index | 152 / 8 | 94.7 (89.8-97.3) | 104 / 16 | 84.1 (75.2-90.0) |
| 55-64 | ΔLinAge3 | 62 / 6 | 90.3 (79.7-95.5) | 62 / 29 | 53.0 (39.9-64.5) |
| | Comorbidity index | 71 / 10 | 85.9 (75.4-92.2) | 62 / 22 | 63.9 (50.4-74.6) |
| 65-74 | ΔLinAge3 | 54 / 17 | 68.4 (54.1-79.0) | 54 / 37 | 31.4 (19.6-43.9) |
| | Comorbidity index | 99 / 41 | 58.3 (48.0-67.4) | 74 / 40 | 45.2 (33.4-56.2) |
| | NHANES-derived CFS | 55 / 16 | 70.8 (56.8-81.0) | 160 / 80 | 49.3 (41.2-56.9) |
| 75-84 | ΔLinAge3 | 38 / 28 | 23.9 (11.0-39.5) | 38 / 37 | 0.0 |
| | Comorbidity index | 51 / 38 | 23.8 (12.6-36.8) | 42 / 37 | 8.9 (2.1-22.0) |
| | NHANES-derived CFS | 43 / 29 | 32.0 (18.6-46.1) | 109 / 99 | 7.7 (3.3-14.4) |

Values are Kaplan-Meier estimates of 18-year survival, with pointwise 95% confidence intervals (CIs) where available. *n* / deaths denotes the number of participants and deaths recorded within 18 years. Low and high groups are defined in Supplementary Table 6. Analyses at ages 65-84 years used a common subset with NHANES-derived Clinical Frailty Scale (CFS) scores.

**Supplementary Table 8. Adverse outcomes during follow-up in the CogAge cohort.**

| Adverse outcome | Participants, *n* (%) |
| --- | --- |
| Death or hospital admission resulting from an ED visit | 21 (29.6%) |
| ED visit | 27 (38.0%) |
| Hospital admission resulting from an ED visit | 19 (26.8%) |
| Mortality | 5 (7.0%) |
| Any fall or fracture | 11 (15.5%) |
| Delirium | 4 (5.6%) |

Values are numbers (%) of participants among the full cohort ($n = 71$). Participants are counted once per outcome and may contribute to multiple categories. ED, emergency department.

**Supplementary Table 9. Baseline characteristics and mortality across NHANES cohorts.**

| Characteristic | NHANES 1999-2000, development | NHANES 2001-2002, validation | NHANES III, external validation |
| --- | --- | --- | --- |
| Participants aged 18-84 years, *n* | 3,691 | 4,193 | 16,889 |
| Chronological age (years) | 45.3 ± 19.5 | 44.6 ± 19.1 | 45.8 ± 19.0 |
| Female sex | 1,911 (51.8%) | 2,173 (51.8%) | 8,955 (53.0%) |
| Race and ethnicity | | | |
| Non-Hispanic White | 1,607 (43.5%) | 2,154 (51.4%) | 6,643 (39.3%) |
| Non-Hispanic Black | 635 (17.2%) | 791 (18.9%) | 4,859 (28.8%) |
| Mexican American | 1,116 (30.2%) | 971 (23.2%) | 4,698 (27.8%) |
| Other | 333 (9.0%) | 277 (6.6%) | 689 (4.1%) |
| Comorbidity index | 0.071 ± 0.079 | 0.070 ± 0.082 | 0.089 ± 0.085 |
| Mortality analysis | | | |
| Participants included, *n* | 3,691 | 4,071 | 16,656 |
| Deaths within 18 years, *n* | 852 | 792 | 4,288 |

Values are presented as mean ± standard deviation or as counts, with percentages where applicable. The “Other” category includes Hispanic participants other than Mexican Americans. The comorbidity index was based on 22 items in continuous NHANES and 17 items in NHANES III. In NHANES 2001-2002, mortality prediction was evaluated in the 4,071 participants with complete baseline profiles for all 58 LinAge3 inputs.

**Supplementary Table 10. Baseline availability of the 58 LinAge3 inputs in NHANES III.**

| Parameter | Ages 18-84, *n* (%) | Ages 85-89, *n* (%) |
|---|---|---|
| Red blood cell count ($10^6$ cells/μL) | 16,065 (95.12%) | 310 (94.22%) |
| Hemoglobin (g/dL) | 16,067 (95.13%) | 310 (94.22%) |
| Hematocrit (%) | 16,065 (95.12%) | 310 (94.22%) |
| Mean cell volume (fL) | 16,066 (95.13%) | 310 (94.22%) |
| Mean cell hemoglobin (pg) | 16,065 (95.12%) | 310 (94.22%) |
| Mean cell hemoglobin concentration (g/dL) | 16,065 (95.12%) | 310 (94.22%) |
| Red cell distribution width (%) | 16,067 (95.13%) | 310 (94.22%) |
| Platelet count ($10^3$ cells/μL) | 16,064 (95.12%) | 309 (93.92%) |
| Mean platelet volume (fL) | 16,067 (95.13%) | 310 (94.22%) |
| White blood cell count ($10^3$ cells/μL) | 16,067 (95.13%) | 310 (94.22%) |
| Lymphocytes (%) | 16,065 (95.12%) | 310 (94.22%) |
| Absolute lymphocyte count ($10^3$ cells/μL) | 16,065 (95.12%) | 310 (94.22%) |
| Monocytes (%) | 4,602 (27.25%) | 104 (31.61%) |
| Absolute monocyte count ($10^9$/L) | 4,579 (27.11%) | 104 (31.61%) |
| Segmented neutrophils (%) | 4,602 (27.25%) | 104 (31.61%) |
| Absolute segmented neutrophil count ($10^9$/L) | 4,579 (27.11%) | 104 (31.61%) |
| Eosinophils (%) | 4,602 (27.25%) | 104 (31.61%) |
| Absolute eosinophil count ($10^9$/L) | 4,579 (27.11%) | 104 (31.61%) |
| Basophils (%) | 4,602 (27.25%) | 104 (31.61%) |
| Absolute basophil count ($10^9$/L) | 4,579 (27.11%) | 104 (31.61%) |
| Serum bicarbonate (mmol/L) | 15,803 (93.57%) | 300 (91.19%) |
| Sodium (mmol/L) | 15,805 (93.58%) | 300 (91.19%) |
| Potassium (mmol/L) | 15,805 (93.58%) | 300 (91.19%) |
| Chloride (mmol/L) | 15,805 (93.58%) | 300 (91.19%) |
| Total calcium (mmol/L) | 15,804 (93.58%) | 300 (91.19%) |
| Phosphorus (mmol/L) | 15,805 (93.58%) | 300 (91.19%) |
| Blood urea nitrogen (mmol/L) | 15,805 (93.58%) | 300 (91.19%) |
| Serum creatinine (μmol/L) | 15,804 (93.58%) | 300 (91.19%) |
| Uric acid (μmol/L) | 15,805 (93.58%) | 300 (91.19%) |
| Glucose (mmol/L) | 15,801 (93.56%) | 300 (91.19%) |
| Serum albumin (g/L) | 15,805 (93.58%) | 300 (91.19%) |
| Total protein (g/L) | 15,805 (93.58%) | 300 (91.19%) |
| Globulin (g/L) | 15,805 (93.58%) | 300 (91.19%) |
| Total bilirubin (μmol/L) | 15,805 (93.58%) | 300 (91.19%) |
| Alanine aminotransferase (U/L) | 15,805 (93.58%) | 300 (91.19%) |
| Aspartate aminotransferase (U/L) | 15,805 (93.58%) | 300 (91.19%) |
| Alkaline phosphatase (IU/L) | 15,803 (93.57%) | 300 (91.19%) |
| Lactate dehydrogenase (U/L) | 15,804 (93.58%) | 300 (91.19%) |
| Serum iron (μmol/L) | 16,095 (95.30%) | 311 (94.53%) |
| Total iron-binding capacity (μmol/L) | 16,068 (95.14%) | 311 (94.53%) |
| Transferrin saturation (%) | 16,049 (95.03%) | 311 (94.53%) |
| Ferritin (μg/L) | 16,064 (95.12%) | 310 (94.22%) |
| Serum folate (nmol/L) | 16,071 (95.16%) | 310 (94.22%) |
| Vitamin B12 (pmol/L) | 8,190 (48.49%) | 159 (48.33%) |
| Glycohemoglobin (HbA1c, %) | 16,183 (95.82%) | 311 (94.53%) |
| Low-density lipoprotein cholesterol (mmol/L) | 15,841 (93.79%) | 310 (94.22%) |
| C-reactive protein (mg/dL) | 15,894 (94.11%) | 304 (92.40%) |
| N-terminal pro-B-type natriuretic peptide (NT-proBNP, pg/mL) | 0 (0%) | 0 (0%) |
| Urine albumin (mg/L) | 16,434 (97.31%) | 285 (86.63%) |
| Urine creatinine (μmol/L) | 16,434 (97.31%) | 285 (86.63%) |
| Urine albumin-to-creatinine ratio (mg/g) | 16,433 (97.30%) | 285 (86.63%) |
| Seated pulse (beats/min) | 16,331 (96.70%) | 320 (97.26%) |
| Systolic blood pressure (mmHg) | 16,276 (96.37%) | 317 (96.35%) |
| Diastolic blood pressure (mmHg) | 16,275 (96.36%) | 317 (96.35%) |
| Body mass index (kg/$m^2$) | 16,844 (99.73%) | 326 (99.09%) |

**Supplementary Table 10. Baseline availability of the 58 LinAge3 inputs in NHANES III.**

| Parameter | Ages 18-84, *n* (%) | Ages 85-89, *n* (%) |
| --- | ---: | ---: |
| Smoking exposure score (range 0-3) | 16,869 (99.88%) | 329 (100%) |
| Comorbidity index (17 items, range 0-1) | 16,036 (94.95%) | 311 (94.53%) |
| Self-health index (range 0-8) | 12,778 (75.66%) | 215 (65.35%) |

Values are the number and percentage of examined participants for whom each input was measured or could be calculated from baseline data before probabilistic principal component analysis. Denominators were 16,889 participants aged 18-84 years and 329 aged 85-89 years. The median number of available inputs was 48 in both age groups (interquartile ranges 48-54 and 47-56, respectively).
